# Modeling Strategies for Genetic Association Studies of Lung Function Decline: Insights from Longitudinal Cohort Data

**DOI:** 10.64898/2026.12.17.26370237

**Authors:** Jingwen Zhang, Matthew Moll, Bonnie K. Patchen, R Graham Barr, Sam Beckx, Steven A. Belinsky, Joshua C. Bis, Guy Brusselle, Jing Chen, Maaike De Vries, Catherine L. Debban, Ralf Ewert, Claudia Flexeder, James Floyd, Myriam Fornage, Sina A. Gharib, Stefan Karrasch, Congjian Liu, Stephanie J. London, Ani W. Manichaikul, Alda Marques, Rui Marçalo, Gabriela R. Moura, Ngoc Quynh H. Nguyen, George T. O’Connor, Elizabeth C. Oelsner, Annette Peters, Tess Pottinger, Jerome I. Rotter, Sujin Seo, Edwin K. Silverman, David Sparrow, Beate Stubbe, Courtney Tern, Martin D. Tobin, Stefan Weiss, Sungho Won, Bing Yu, Yohannes Tesfaigzi, International COPD Genetics Consortium, Patricia A. Cassano, Dana B. Hancock, Lies Lahousse, Stephen I. Rennard, Joseph E. Schwartz, Matthew Strand, Seung Hoan Choi, Josée Dupuis, Michael H. Cho

## Abstract

**Background:** Decline in lung function is a principal determinant of disease progression for chronic obstructive pulmonary disease (COPD) and other respiratory conditions, representing a critical endpoint for therapeutic intervention. Although genetic factors are known to influence lung function decline, identifying well-replicated variants has been challenging due to the complexity of longitudinal phenotypes and limited statistical power in existing studies.

**Methods:** We systematically compared statistical approaches for modeling lung function decline in simulation studies and real data applications, considering linear mixed-effects (LME) models and generalized estimating equations (GEE) under different parameterizations and settings. Using longitudinal measures of forced expiratory volume in 1 second (FEV_1_) from up to 48,053 participants across 13 cohort studies, we tested genetic variants previously identified in genome-wide association studies (GWAS) of lung function. We also conducted power calculations and examined how specification of smoking variables influenced model performance.

**Results:** Compared with GEE, LME models were substantially more powerful in simulation, with variable control of Type I error depending on the appropriate specification of random effects. In real data, we found evidence supporting modeling smoking as a time-fixed fixed-effect. Across all LME models, consistent current smoking accelerated FEV_1_ decline by 7.1 to 10.6 mL/year. None of the tested variants, including the previously reported rs507211 (*ME3*), was consistently and convincingly associated with decline across model types. Power calculations suggest that larger studies (>120,000 individuals) may be needed to achieve adequate power to detect low-frequency genetic variants with small effects on decline.

**Conclusions:** Our evaluation supports LMEs, with appropriately specified random effects, for genetic association studies of lung function decline because of their favorable power and Type I error control in settings with substantial variability in lung function trajectories and irregular visit timing.

## Introduction

Lung function declines with age, and this decline varies between individuals^1,2^. There has been substantial interest in identifying trajectories and associated biological factors driving these changes and variations, including studies of cigarette smoking exposure, chronic obstructive pulmonary disease (COPD), and genetic associations^3–6^. Lung function decline is closely associated with progression of COPD and other respiratory conditions, representing an important target for intervention^7^. Faster decline in lung function, usually defined as a decline in forced expiratory volume in 1 second (FEV_1_), is linked to morbidity and mortality, and identifying the determinants of low lung function and accelerated lung function decline is essential for developing interventions^8,9^.

A key goal of modeling FEV_1_ decline is to identify actionable aspects of lung function decline to facilitate therapeutic intervention. Small effect sizes do not negate the biologic or therapeutic relevance of identified genetic variants. For example, dyslipidemia-associated genetic variants in *HMGCR* have small genetic effects (0.07 standard deviations)^10^, yet targeted medications have a large effect on reducing low-density lipoprotein (LDL) cholesterol. A more comprehensive analysis found drugs with genetic support are 2.6 times more likely to succeed in clinical trials, regardless of effect size or allele frequency^11^. Therefore, as targeting LDL can modify risk trajectories for coronary heart disease, genetically influenced pathways related to lung function decline, even with small genetic effects, may represent important therapeutic targets. To this end, identifying genetic variants associated with decline is important, yet few such associations have been consistently replicated.

Large genetic cohort studies enable testing of millions of variants to identify determinants of low lung function and accelerated decline. Studies in families and unrelated individuals have found that genetic factors influence both cross-sectional lung function and change in lung function over time^12–14^. Yet, genetic associations with decline identified through genome-wide association studies (GWAS) have been difficult to establish with robust statistical evidence and to replicate independently, highlighting important challenges^15^. One challenge is that these studies aim to detect small effect sizes in large samples, requiring careful attention to false positives and negatives (Type I and Type II errors), which may not be apparent in epidemiologic studies that test fewer predictors. Prior GWAS of longitudinal lung function decline phenotypes have used linear regression with an estimated slope^3,16–21^ and linear mixed-effects (LME) models^5^. In such longitudinal studies, the interaction effects between a single nucleotide polymorphism (SNP) and time (SNP × time) represent the effects of the SNP on FEV_1_ decline. However, misspecification of the main effects can lead to inflated Type I error^22,23^.

To address the issue of inflated Type I error, Tchetgen Tchetgen and Kraft^24^ proposed using robust standard errors (SEs) based on the sandwich variance estimator, which can be implemented efficiently in large datasets through generalized estimating equations (GEE)^25^. This issue of controlling for Type I error was the motivation for a recent GWAS of FEV_1_ decline using GEE with robust SEs^26^. However, the tradeoffs between these approaches are not well understood and relatively understudied, particularly in the context of lung function decline. Lung function measurements are inherently variable; a decline at one visit may be followed by an improvement at a subsequent visit. Moreover, factors such as age versus observed time^27^, nonlinear decline^28^, and the impact of time-varying smoking status^6,29^ further complicate the modeling process.

In this study, we evaluated a range of modeling approaches to identify the most effective framework for assessing genetic associations with lung function decline using longitudinal FEV_1_ measurements. We first conducted simulations, informed by cohort data, to compare the performance of different modeling approaches. We then applied a representative subset to 13 cohorts to test the effects of cigarette smoking, as a positive control, and selected genetic variants. Our study fills a gap in the systematic comparison of models for lung function decline and provides evidence-based guidance for selecting models to identify underlying genetic factors.

## Methods

### Overview of study design

The study consists of preliminary evaluations in a subset of cohorts, systematic comparisons of modeling approaches using real cohort-informed simulation data, and application of selected models to real world data across multiple cohorts to test effects of cigarette smoking and genetic variants (**Figure 1**). To ensure consistency, all cohorts used the same standardized analysis script available at https://github.com/zjwlucy/Decline_Package, where the simulation script is also provided. Institutional review board (IRB) and ethical approvals were obtained for each cohort, and cohort details are included in the **Supplementary** file.

**Figure 1.**
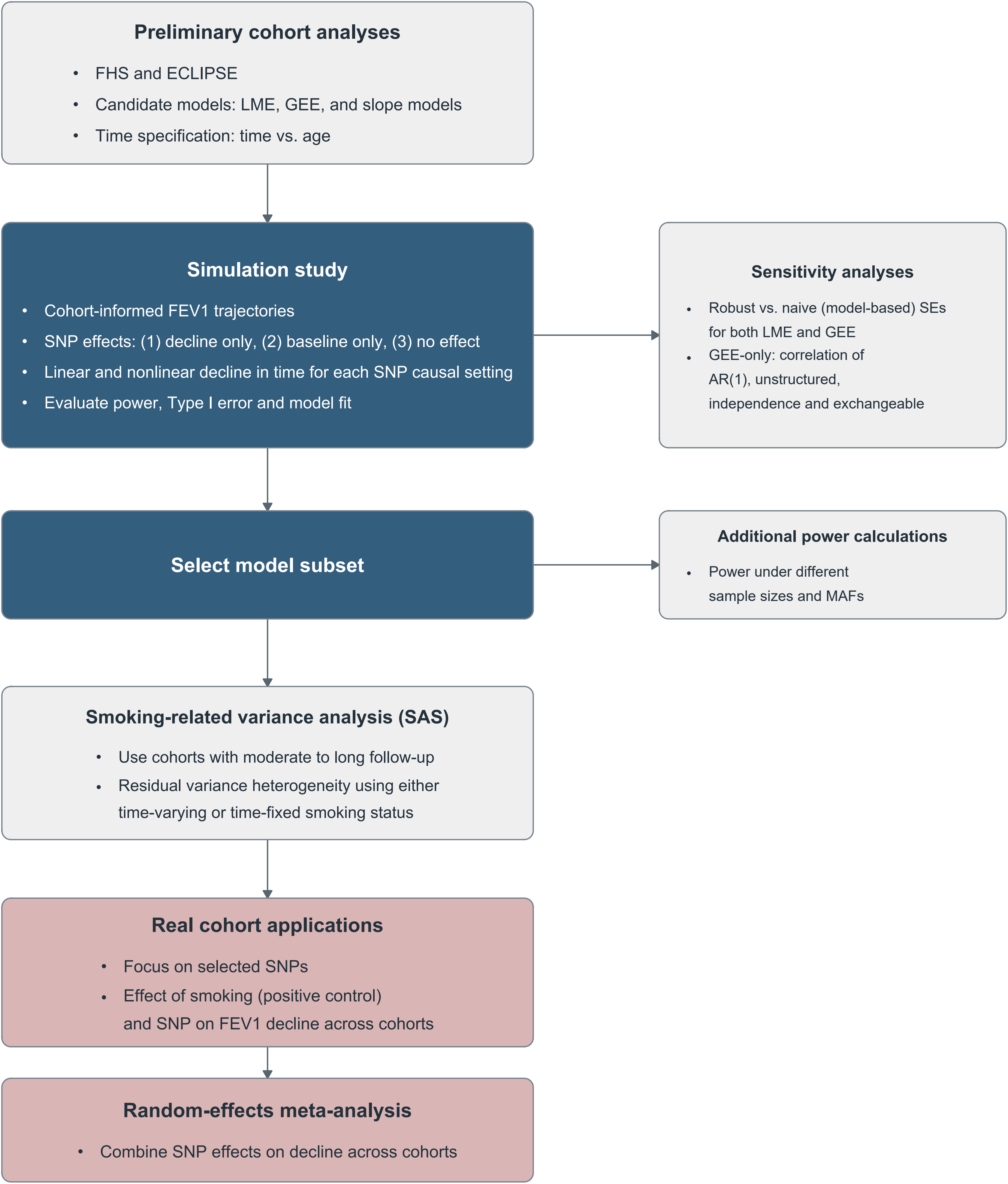
Schematic of study design. Abbreviations: FHS = Framingham Heart Study; ECLIPSE = Evaluation of COPD Longitudinally to Identify Predictive Surrogate Endpoints; LME = linear mixed effects models; GEE = generalized estimating equations; SNP = single nucleotide polymorphism; FEV_1_ = forced expiratory volume in 1 second; SE = standard error; MAF = minor allele frequency.

Our primary reference cohorts were the Framingham Heart Study (FHS)^30,31^ and Evaluation of COPD Longitudinally to Identify Predictive Surrogate Endpoints (ECLIPSE)^32^, representing the general population and a smoking-enriched population, respectively. Preliminary evaluations on these two cohorts were used to inform key modeling decisions for subsequent analyses, such as the consideration of linear or nonlinear effects, different lung function trajectories, time versus age, and model types. Spaghetti plots showing individual FEV_1_ trajectories over time in the two cohorts were generated.

### Simulation studies

Simulation studies were guided by a combination of prior literature^1,4–6,33,34^, preliminary analysis, and real data from research cohorts. FEV_1_ was simulated based on the actual age of 3,258 unique individuals from the FHS Offspring cohort^30,31^ to replicate the distribution of baseline age, number of exams per individual, and patterns and durations of exam visits from a real cohort. FHS was selected because it is characterized by a larger sample size with longer follow-up time.

We first generated “normal” FEV_1_ decline as a function of age under a mixed-effects model framework for all individuals. Parameter values for fixed effects, covariance, and all other factors used in this simulation were obtained by extracting estimates from an LME^35,36^ model applied to the FHS data, using an unstructured covariance matrix for the random effects and a first-order autoregressive (AR(1)) structure for the residual variance. To reflect the diverse patterns of lung function decline observed in real data, seven FEV_1_ decline groups in total, including normal decline, were simulated. Based on the lung function trajectories reported in adulthood^1,9^, a subset of individuals with normal FEV_1_ were then modified to create six additional decline groups, while the remaining individuals retained the normal trajectory. The six additional groups represented three trajectory patterns, each simulated at two levels of severity: (1) “low baseline”, with a lower starting FEV_1_ but the same rate of decline as the normal group; (2) “rapid decline”, with a normal starting FEV_1_ but a faster rate of decline; and (3) “low baseline, rapid decline”, combining both patterns.

#### Genetic variant

To introduce genetic effects, we assumed an additive model, with genotypes corresponding to 0, 1, or 2 copies of the variant allele (homozygous reference, heterozygous, and homozygous variant). Previously generated FEV_1_ trajectories were further modified by adding SNP-related effects. We simulated a genetic variant under Hardy-Weinberg equilibrium that was designed to have either (a) an effect on FEV_1_ decline only, (b) an effect on baseline FEV_1_ only, or (c) no effect, to assess the power and Type I error control of the selected models. **Linear versus nonlinear in time**: Both the linear and nonlinear decline simulations followed the same design described above, with the nonlinear setting additionally including a quadratic time term in the initial normal FEV_1_ trajectory before constructing the other six decline groups. Therefore, nonlinearity was introduced in the relationship between FEV_1_ and time, not in the SNP effect.

The simulation process was repeated 7,000 times for each causal scenario. Further details of simulation studies are provided in the **Supplementary Methods**.

### Model selection and evaluation

In longitudinal studies, the interaction between a predictor and time on a repeatedly measured outcome represents the effect of that predictor on change in the outcome over time. When longitudinal FEV_1_ is used as the outcome, this effect is captured by the **SNP × time** interaction, which represents the effect of the SNP on change in FEV_1_ over time (i.e., FEV_1_ decline). However, FEV_1_ decline may reflect both normal aging and disease progression^27^, so the impact of using time or time-varying age as the time-related variable is unclear. In some cases, the slope, calculated by dividing the difference between two FEV_1_ measurements by the time interval between them, can also be used as the outcome. Here, we refer to this type of approach as a “**slope model**”, which can be implemented as either a longitudinal model (LME or GEE) or a linear model (LM), depending on the number of repeated FEV_1_ measurements and the model parameterizations. The main effect of a SNP in a slope model corresponds to the SNP × time interaction in a longitudinal model. Differences in performance between slope models and conventional longitudinal models remain relatively unexplored.

Motivated by these considerations, we selected 27 models for evaluation in simulation studies (descriptions provided in **Table S1**), including 16 LME models^35,36^ (including several slope models) and 11 GEE models^25^ with AR(1) correlation structure (including one slope model). Importantly, LME model 16 uses the slope calculated from the first and last FEV_1_ measurements. Without a kinship matrix or residual variance grouping, the model reduces to a simple LM. Therefore, LME model 16 was fitted as an LM in simulation studies but as an LME in real data applications. These selected models cover various parameterizations of time-related variables, the inclusion of quadratic terms, and different random-effects structures. In general, LME models are fitted with model-based SEs, and GEE models typically use robust SEs for valid inference under misspecification of the working correlation structure. To assess model behaviors under different SEs, we further repeated the simulations using robust SEs for LME models and model-based SEs for GEE models as a sensitivity analysis. Moreover, we evaluated GEE models with unstructured, independence, and exchangeable correlation structures, in addition to our primary choice of AR(1) (**Figure 1**). We fitted LME models using the *lme4* package^37^ and GEE models using the *geepack* package^38,39^ in R.

For performance evaluations, we calculated the coefficient estimate (*β*) and SE for the SNP × time interaction, the Akaike information criterion (AIC)^40^ and convergence rate for LME models, the quasi-likelihood under the independence model criterion (QIC)^41^ for GEE models, and the computational time. All measures were averaged across simulation replicates. When the simulated SNP had a true effect on FEV_1_ decline, **empirical power** was calculated as the proportion of simulation replicates in which the SNP × time interaction (or SNP × age interaction when age was used as the time variable, or the SNP main effect in the slope models) was statistically significant. Power was evaluated at significance thresholds of α = 0.05 and α = 0.01. The **empirical Type I error rate** was calculated as the proportion of replicates in which a null SNP was falsely identified as having a significant interaction effect on decline.

Based on these metrics and model interpretability, we selected a subset of models for further comparisons to examine the impact of sample size and minor allele frequency (MAF) on power. Assuming a constant effect size of 2.09 mL/year based on prior literature^5^, power was calculated using summary measures obtained from simulation studies and plotted across a range of sample sizes for several fixed MAF values. The same subset of models was later used to evaluate the effects of smoking and genetic variants in real world research cohorts.

### Real cohort applications

#### Dataset processing and preparation

Cohorts were required to have variables used in the models (outcome and covariates), including pre-bronchodilator FEV_1_ measurements in milliliters (mL), time since the baseline exam (years), age, sex, baseline height, smoking status, and pack-years of smoking. Additional information, such as FEV_1_ percent (%) predicted and the ratio of FEV_1_ to forced vital capacity (FEV_1_/FVC), was reported when available. Basic data preprocessing and calculation of derived measures were conducted by each participating cohort according to its own appropriate procedures. Variable names were harmonized prior to implementation of the analysis code. For cohorts including multiple ancestries, analyses were conducted separately within each ancestry group. For this study, each cohort included individuals with acceptable FEV_1_ measurements (via spirometry) and available genotype data for the selected SNPs.

#### Cigarette smoking

is well known for its effects on lung function decline, however in longitudinal cohorts, cigarette smoking behaviors, including status and number of cigarettes smoked per day, may vary with time. In addition, failing to account for heteroskedasticity can reduce the power to detect genetic associations^42,43^. As a result, in LME models, we accommodated heteroskedasticity by allowing residual variances to differ across prespecified smoking groups. However, smoking status in longitudinal studies can be specified in different ways: time-varying or time-fixed. Time-varying smoking status was defined as a three-level categorical variable (never, former, or current smoking) assessed at each visit, allowing a participant’s status to change over time. Time-fixed smoking status was defined as a four-level categorical variable summarizing each participant’s smoking pattern across visits (consistently never, consistently former, consistently current, or changing status), so that each participant was assigned a single category for the entire follow-up period. It was unclear which definition should be used to define residual variance groups and as fixed-effect covariates. Therefore, we conducted preliminary analyses in cohorts with moderate to long follow-up, comparing model performance under different smoking-status specifications using AIC (**Supplementary Methods**). The cohorts considered include FHS^30^, the Coronary Artery Risk Development in Young Adults (CARDIA) study^44^, the Cardiovascular Health Study (CHS)^45^, and the Multi-Ethnic Study of Atherosclerosis (MESA)^46^.

#### Main genetic association analyses

Depending on the model specification, different combinations of covariates were included, such as time since baseline exam, age, baseline height and pack-years of smoking, smoking status, cohort-specific genetic principal components (PCs), and genetic variants of interest selected based on prior literature (see below). Following preliminary analyses, we used time-fixed smoking status both as a fixed-effect covariate and to define group-specific residual variances to accommodate heteroskedasticity. Based on literature review, we selected SNPs previously found to be associated with smoking behavior^47–49^ (rs8040868 / 15q25), cross-sectional lung function^50^(rs6537292 / *HHIP*, rs2070600 / *AGER*), or FEV_1_ decline (rs3741240 / *CC16*^51,52^, rs4077833 / *IL16*^5^, rs507211 / *ME3*^5^). We also included a set of expected negative-control SNPs, selected using vSampler^53^ to match the characteristics of the test SNPs. For the main analysis, we first fitted all selected models using time-fixed smoking status as one of the covariates and evaluated the smoking status × time interaction as a positive control, without including SNP terms. We then added the SNP main effect and SNP × time interaction and evaluated the association between each genetic variant and FEV_1_ decline. Different from simulation studies, LME models were fitted using the *glmmkin* function from the *GMMAT* package^54^ to account for relatedness through a kinship matrix when necessary.

To combine results across cohorts, we performed random-effects meta-analyses of the SNP × time interaction estimates (or main effect from slope models) using the *metafor* package^55^ in R. Although random-effects meta-analyses may have lower power than fixed-effect meta-analyses, they better align with our aim of estimating effects while accounting for heterogeneity across cohorts. We applied the Benjamini-Hochberg^56^ correction to random-effects meta-analysis P-values and identified associations with FEV_1_ decline at a false discovery rate of less than 0.1.

## Results

### FEV_1_ variability within and between individuals

To inform our simulations, we examined the FHS, a general population, family-based study with decades of follow-up, and contrasted it with ECLIPSE, which recruited predominantly COPD cases and tracked FEV_1_ every 6 months over a three-year period. We observed considerable variability in FEV_1_ measurements at the population level (**Figure 2**). Further examinations of 100 randomly selected individuals from each cohort (**Figures 2C** and **2D**) revealed that periods of decline were frequently interspersed with periods of improvement, or vice versa. We observed a negative correlation between adjacent slopes, and baseline FEV_1_ at the initial visit was significantly lower than at subsequent visits in ECLIPSE. This finding may reflect incomplete recovery from a prior exacerbation or ascertainment. We therefore excluded the initial FEV_1_ measurement of ECLIPSE from subsequent analyses.

**Figure 2.**
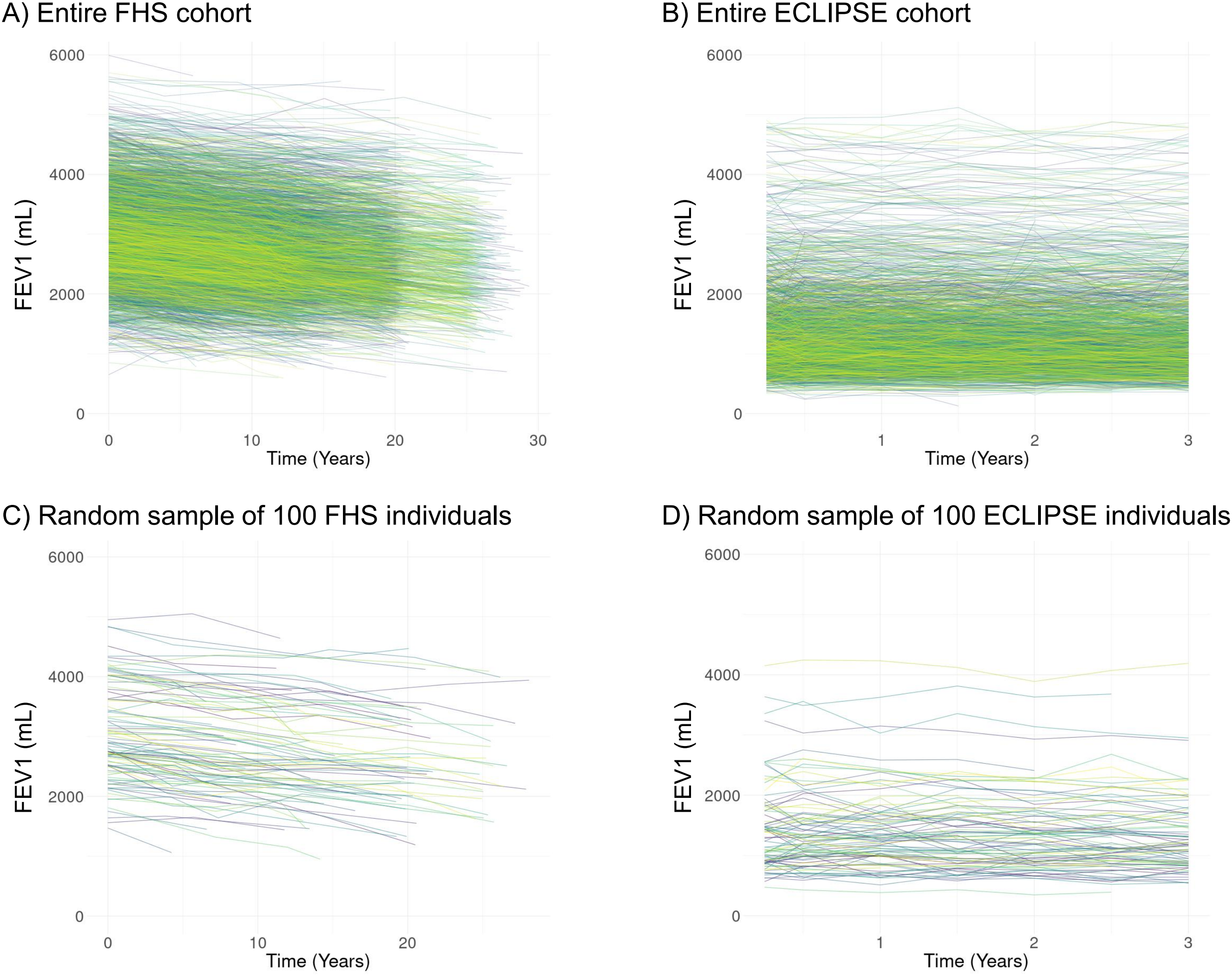
Spaghetti plots from A) entire FHS cohort, B) entire ECLIPSE cohort, C) random sample of 100 FHS individuals, D) random sample of 100 ECLIPSE individuals. Abbreviations: FHS = Framingham Heart Study; ECLIPSE = Evaluation of COPD Longitudinally to Identify Predictive Surrogate Endpoints; COPD = chronic obstructive pulmonary disease; FEV_1_ = forced expiratory volume in 1 second.

### Model comparisons using simulated data

Simulation results are shown in **Figures 3-5**, **Figures S1-S4**, **Table 1** (selected subset of models) and **Tables S2-S3** (full results on all models).

**Figure 3.**
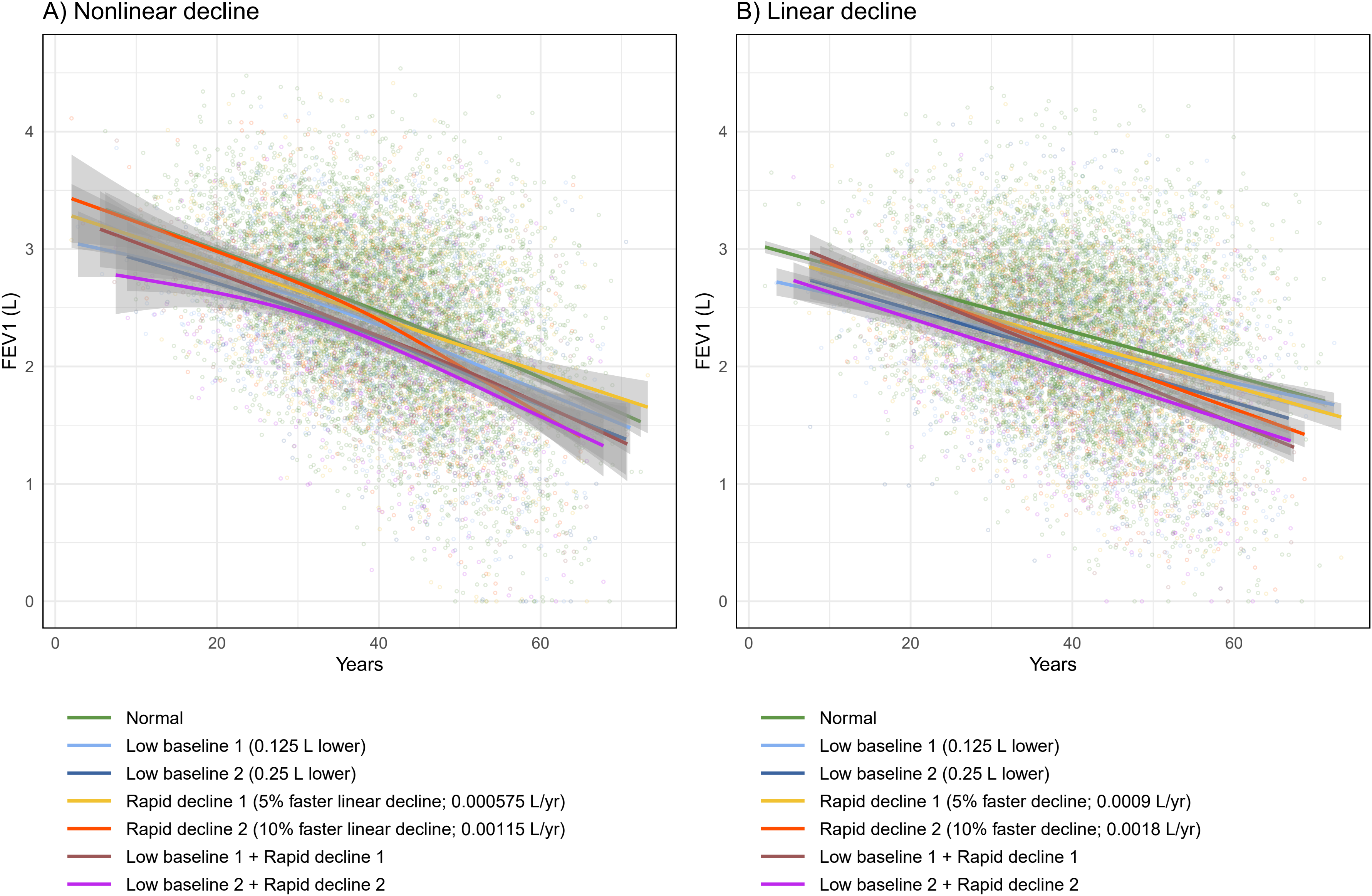
Simulated trajectories of FEV_1_ decline based on 7 possible groups. Abbreviations: FEV_1_ = forced expiratory volume in 1 second.

**Table 1.** Summary of simulation results for selected models under a nonlinear decline in FEV_1_ over time, with a SNP affecting FEV_1_ decline (slope) and a true per-allele effect of −0.0006325. Different parameterizations of LME and GEE models are considered. Note that LME models 15 and 16 and GEE model 11 are all slope models that use FEV_1_ slopes as the outcome. Because only one observation from each subject is used, and neither a kinship matrix nor residual variance grouping is included, LME model 16 here is equivalent to a linear model (see **Table S1**). An “*” indicates an interaction. The "Term of interest" column identifies the model term used to evaluate the SNP effect on FEV_1_ decline (interaction term for regular longitudinal models; main effect for slope models). Abbreviations: FEV_1_ = forced expiratory volume in 1 second; LME = linear mixed-effects models; GEE = generalized estimating equations; Snp = single nucleotide polymorphism; Time = time in study; Age = age in years; Timesq= time squared; Snp_s = effect of SNP on decline in the slope model; Int = intercept; SE = standard error; AIC = Akaike Information Criterion; QIC = Quasi-likelihood under the Independence model Criterion.

| **SNP(0,1,2) affects SLOPE** |  |  |  |  |  |  |  |  |
| **LME** |  |  |  |  |  |  |  |  |
| *model* | *Fixed effects* | *Random effect* | *Term of interest* | *avg. beta* | *avg. SE* | *% significant (p < 0.05) (i.e., empirical **Power**)* | *mean AIC* | *% converged* |
|---|---|---|---|---|---|---|---|---|
| 1 | snp*time, age | time | snp:time | -0.00065 | 0.00053 | 22.9% | -1423 | 98.9% |
| 3 | snp*age, time | age | snp:age | -0.00063 | 0.00051 | 23.7% | -1522 | 84.0% |
| 7 | snp*time, age, baseline age*time | time | snp:time | -0.00065 | 0.00052 | 23.7% | -1534 | 95.7% |
| 9 | snp*time, age, timesq | time | snp:time | -0.00065 | 0.00053 | 22.9% | -1476 | 99.0% |
| 15 | snp_s, age | int | snp_s | -0.00063 | 0.00067 | 13.6% | -32315 | 100.0% |
| 16 | snp_s, age | none | snp_s | -0.00063 | 0.00065 | 15.8% | -14468 | - |
| **GEE** |  |  |  |  |  |  |  |  |
| *model* | *Fixed effects* | *Random effect* | *Term of interest* | *avg. beta* | *avg. SE* | *% significant (p < 0.05) (i.e., empirical **Power**)* | *mean QIC* | *% converged* |
| 1 | snp*time, age | - | snp:time | -0.00060 | 0.00060 | 18.1% | 4349 | - |
| 2 | snp*age, time | - | snp:age | -0.00061 | 0.00057 | 19.4% | 4349 | - |
| 11 | snp_s, age | - | snp_s | -0.00061 | 0.00063 | 16.2% | 16 | - |

#### Linear versus nonlinear decline

Based on AIC, adding nonlinear time terms improved the fit of LME models to simulated data with nonlinear decline (**Table S2**), with the lowest AIC observed for LME model 8 (the model with an age × time interaction), but did not improve the fit for data with linear decline (**Table S3**). QIC differed little across GEE models. As expected, overall power decreased when the decline pattern changed from linear to nonlinear. However, within a given decline pattern, models with linear and quadratic time terms showed similar power (**Table 1** and **Tables S2-S3**). For example, comparing LME model 1 (SNP × time + age) to LME model 9 (SNP × time + age + time^2^), power was around 23% in both models under a nonlinear decline assumption. Models with a baseline age × time or age × time interaction also had similar power (∼24% for LME models 7 and 8); thus, the better fit of more complex time terms did not translate into a meaningful gain in power. **Age versus time**: We found that models using different combinations of age, baseline age, and time in study had similar performance in terms of power and Type I error control. However, LME models with age as the random slope tended to have lower convergence rates. For both LME and GEE models, including both SNP × age and SNP × time interactions in the same model further reduced power.

#### Type I error

Most models showed reasonable control of Type I error at α=0.05, with two exceptions for LME models. Type I error was inflated in LME model 13 (∼22%) and model 14 (∼8%) (**Table S2**, **Figures S1–S2**); both were models that included a random intercept but no random slope for time/age. Among LME models, robust and model-based SEs generated similar results except in the random-intercept-only models (models 13 and 14), where Type I error was controlled only when robust SEs were implemented (**Figure S3**). This suggests that model-based SEs are appropriate when the random-effects structure, especially the random slope, is correctly specified. In contrast, when the random slope part of LME is misspecified, robust SEs seem to be more reasonable in terms of controlling Type I error. Among GEE models, we also observed inflated Type I error when GEE models were fitted without robust SEs or when the working correlation structures were incorrectly specified. Under our simulation settings, the performance of GEE also depended on the choice of working correlation structures. More results from the sensitivity analysis of GEE under different correlation structures were discussed in the **Supplementary Results** and **Figure S4**.

#### Power

In general, LME models had higher power than GEE models regardless of the decline patterns and model settings. Under a nonlinear decline pattern (**Table 1** and **Table S2**), we noted a marked difference in power between GEE and LME models, with an average of 24% power for LME vs 18% power for GEE, excluding models that tested both SNP × age and SNP × time interactions. Similarly, under a linear decline pattern with a larger simulated effect size (**Table S3**), power was around 50% for LME and 38% for GEE. Interestingly, among the slope models (LME model 15 and LME model 16, and GEE model 11), the GEE slope model, which used repeated measures of slopes as the outcome, had slightly higher power (16.2%) than the LME slope models (13.6% for model 15 and 15.8% for model 16). Notably, LME model 16 here was a linear model using a single measure of FEV_1_ slope as the outcome. It had more power than LME model 15, which used repeated slopes as the outcome along with random intercepts. We summarized the comparisons of Type I error and power across different models in **Figure 4**.

**Figure 4.**
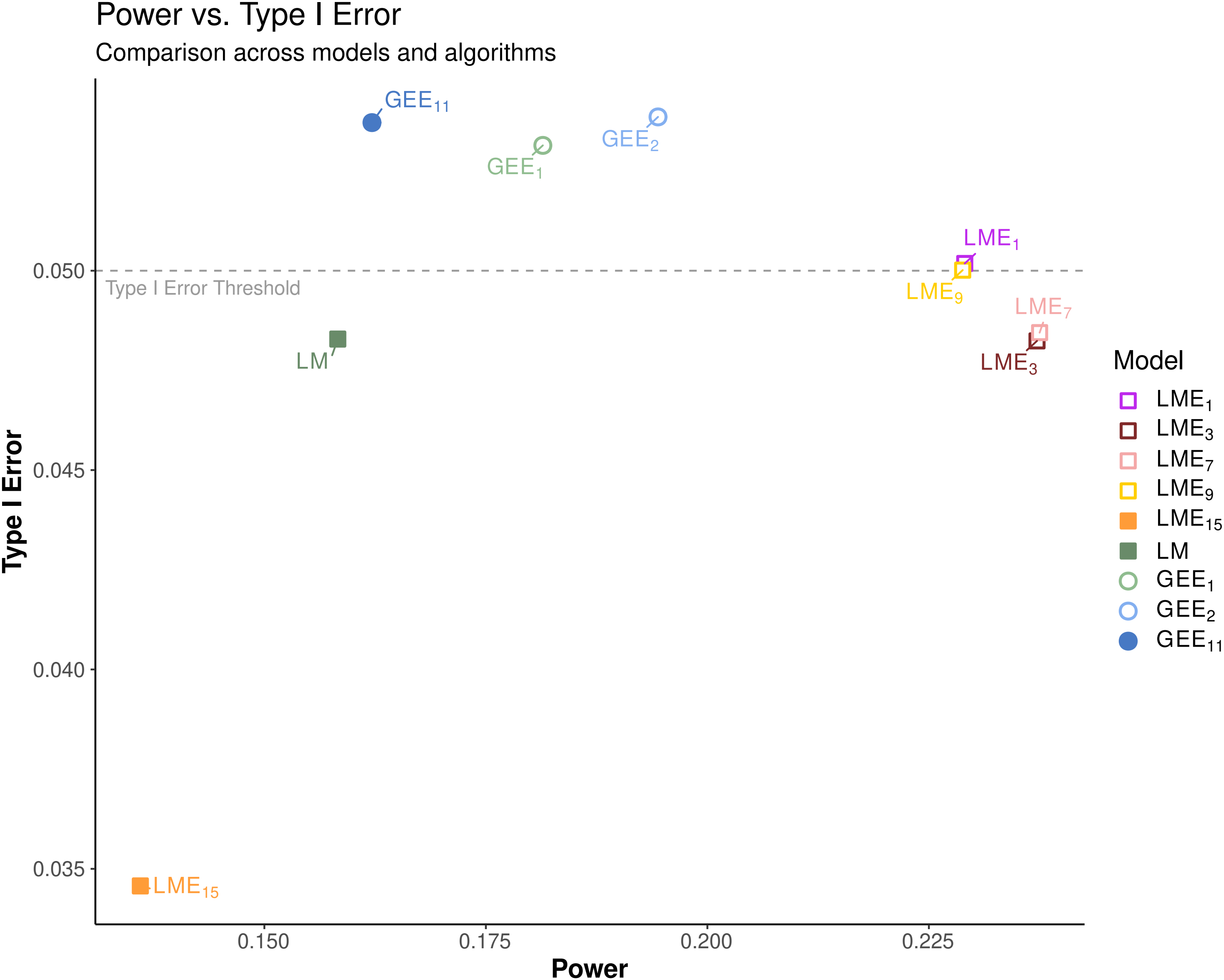
Plot of empirical type I error (y-axis) and power (x-axis) for each model carried forward for testing in real cohorts under the nonlinear decline scenario. Colors represent different models. Squares indicate LME models (including LME 16, which is LM in simulation) and circles indicate GEE models. Filled shapes represent slope models. The dashed line indicates the nominal 5% type I error rate. Abbreviations: LME = linear mixed effects; LM = linear model; GEE = generalized estimating equations.

### Model subset selection and additional power evaluation

Based on the simulation results, a subset of representative models for further power analysis and testing across all study cohorts was selected considering model fit, Type I error control, power, and interpretability of covariates. The final model set included nine models (**Table 1**): six LME models (including two slope models) and three GEE models (including one slope model). This set was sufficient because it covered models with and without a quadratic time term and slope models, while maintaining internal consistency in parameterization and higher interpretability.

Using estimates from simulations and assuming a fixed effect size, we further evaluated statistical power across a range of sample sizes and MAFs for the final model set (**Figure 5**). At a MAF of 0.2, several models achieved 80% power with fewer than 10,000 samples. However, as the MAF decreased, larger sample sizes were required for the same amount of power. Based on **Figure 5**, for an allele frequency of 0.01 (a value recently reported by Patchen et al.^26^), more than 120,000 samples would be required to achieve 80% power to detect an effect size of 2.09 mL/year.

**Figure 5.**
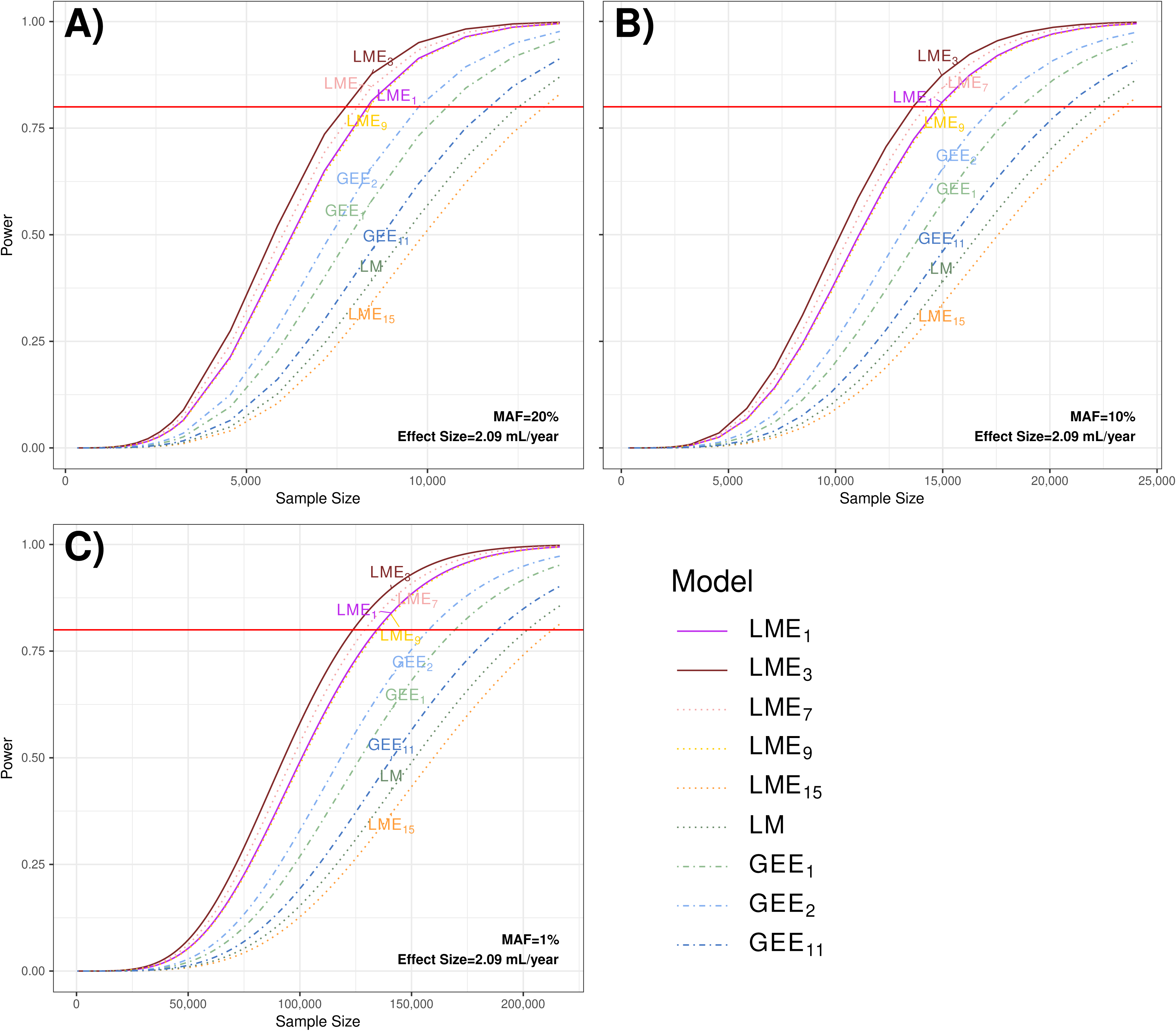
Power of the models carried forward for testing in real cohorts, as a function of sample size, at a MAF of A) 20%, B) 10%, and C) 1%. Power was calculated for a two-sided test at the genome-wide significance α = 5×10^-8^, assuming an effect size of 2.09 mL/year on lung function decline under the nonlinear decline scenario. The red horizontal line indicates 80% power. Abbreviations: MAF = minor allele frequency; LM = linear model (also named as LME model 16); LME = linear mixed effects; GEE = generalized estimating equations.

### Preliminary analysis supports time-fixed smoking status for fixed effects, while the optimal residual variance grouping varied across cohorts

Specifying smoking status as **time-fixed** in the fixed effects improved model fit relative to time-varying status in the regular LME models (1, 3, 7, 9) and achieved comparable performance in the LME slope models, in all four cohorts and regardless of how residual variances were grouped (**Table S4**). In contrast, the preferred residual variance grouping differed by cohort. Grouping by time-fixed status was preferred in CHS and usually in MESA, the cohorts with shorter follow-up. Grouping by time-varying status was consistently preferred in CARDIA, and the two groupings performed similarly in FHS. When compared with grouping by baseline status, grouping by time-fixed status improved fit in FHS, CARDIA, and CHS, most markedly in CARDIA, which had the highest proportion of participants who changed smoking status among these four cohorts (>20%, **Table S5**). The choice between time-fixed and time-varying status seemed to be affected by multiple factors including age, follow-up length, number of visits, and proportion of individuals with inconsistent smoking status. Overall, the comparison supported the use of time-fixed smoking status for fixed effects.

### Smoking and selected SNP associations with FEV_1_ decline in multiple research cohorts

Using the selected models, we investigated the association of time-fixed smoking status and selected SNPs with FEV_1_ decline across 58,083 individuals from 13 cohorts, with up to 48,053 individuals included in a single meta-analysis. Cohort-specific characteristics are provided in **Table S5**. The smoking-enriched cohorts tended to be older, primarily White, and had lower baseline FEV_1_ and FEV_1_/FVC. Follow-up periods varied widely, with the longest in CARDIA (mean ∼18 years) and the shortest in ECLIPSE (mean 2.6 years).

As the first step of the association analysis, we examined the interaction between smoking and time on FEV_1_ as a positive control. A random-effects meta-analysis of each model (**Figure S5**, **Table S6**) confirmed that current smoking was, as expected, associated with an accelerated decline in FEV_1_. The 95% confidence intervals of the effect estimates overlapped between meta-analyses of the different LME models, with a mean of 7.1 to 10.6 mL/year excess decline for consistent currently smoking individuals. Notably, the smallest P-values were for the slope models, in particular the model using repeated slopes with a random effect for intercept (model 15), with a P-value of 5.4×10^-21^.

We then tested a set of SNPs chosen based on a literature review of SNPs associated with FEV_1_ or FEV_1_ decline and their availability (**Table 2**). Forest plots showing the random-effects meta-analysis results for each SNP in the LME (**Figure 6** and **Figure S6**) and GEE (**Figures S7** and **S8**) models are presented. After adjusting for multiple comparisons, rs507211 was significantly associated with FEV_1_ change in LME models 1, 3, 7, and 9 (e.g., P = 0.002 in model 1) but not in the slope models or the GEE models. This variant was previously reported to be associated with FEV_1_ change^5^. As several cohorts overlapped between our study and that of Tang et al.^5^, we repeated the analysis excluding overlapping cohorts, and while the observed effect estimates were in the same direction, they were attenuated (0.41–0.67 vs 0.55–0.78 mL/year in LME models 1, 3, 7, and 9) and not statistically significant (P = 0.04–0.07; **Figure S9**) after multiple-testing correction. Among other previously reported decline-associated and cross-sectional lung function-associated SNPs, as well as the chosen random SNPs, a few associations passed the multiple-testing threshold in certain models (rs3741240 in LME models 1 and 9; rs6537292 in GEE model 1; rs112409184 and rs4304998 in LME models 1 and 9), but none was significant in more than two of the models tested. Full meta-analysis results were provided in **Table S7.**

**Figure 6.**
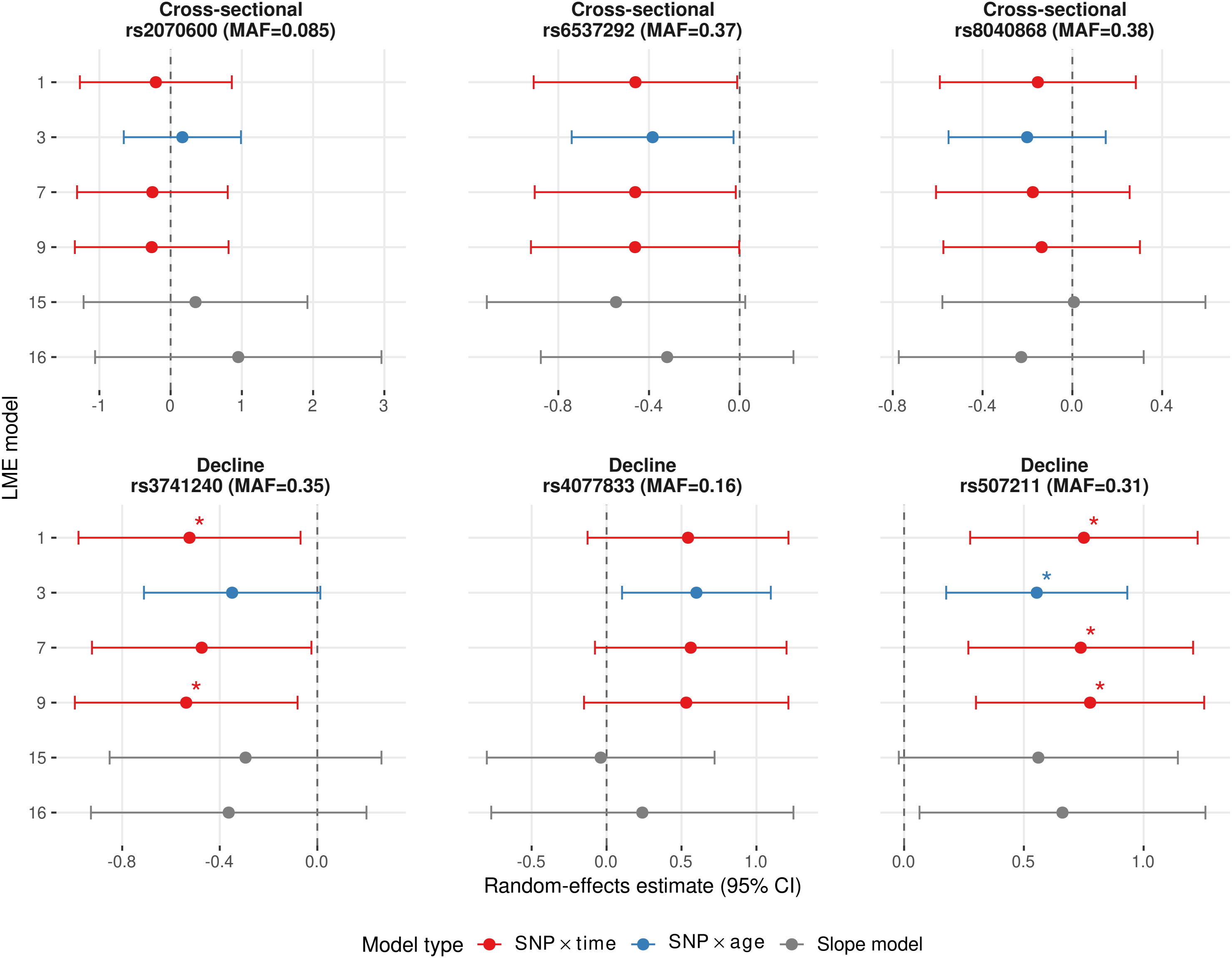
Meta-analysis results for SNP associations with FEV_1_ decline in LME models. MAF in each panel is the sample-size-weighted average across contributing cohorts. Random-effects meta-analysis estimates and 95% confidence intervals are shown for each LME model. Colors represent the model type: SNP × time (red), SNP × age (blue), and slope models (LME models 15 and 16; grey). * denotes effects with BH-adjusted P-values < 0.1, with adjustment performed within each model across the 12 SNPs tested. The dashed vertical line indicates no effect. When excluding discovery cohorts from Tang et al.^5^, estimates for rs507211 in models 1, 3, 7, and 9 remained in the same effect direction but were attenuated and no longer statistically significant (**Figure S9**). Abbreviations: LME = linear mixed effects; SNP = single nucleotide polymorphism; FEV_1_ = forced expiratory volume in 1 second; MAF = minor allele frequency; BH = Benjamini-Hochberg.

**Table 2.** SNPs selected for evaluating a subset of models in real world research cohorts. The table is ordered first by the category of previously reported associations and then by rsID. Abbreviation: SNP = single nucleotide polymorphism.

| ***SNP rsID*** | ***MAF SNP (TopMed)*** | ***index SNP rsID*** | ***SNP location (b37)*** | ***Rationale*** | ***Category*** |
|---|---|---|---|---|---|
| rs2070600 | 0.033862 | rs2070600 | 6:32151443:C:T | *AGER* - lead variant for lung function, also less common<sup>50</sup> | Cross-sectional |
| rs6537292 | 0.283634 | rs6537292 | 4:145469968:G:T | *HHIP* - lead variant in largest GWAS meta-analysis for lung function<sup>50</sup> | Cross-sectional |
| rs8040868 | 0.364642 | rs8040868 | 15:78911181:T:C | *CHRNA5* - lead snp for COPD association, smoking behavior<sup>48,49</sup> | Cross-sectional |
| rs3741240 | 0.303752 | rs3741240 | 11:62186542:G:A | *CC16* - lead SNP (MR analysis lung function decline)<sup>52</sup> | Decline |
| rs4077833 | 0.241411 | rs4077833 | 15:81632683:G:C | *IL16* - SNP Tang et al - see effect in different models<sup>5</sup> | Decline |
| rs507211 | 0.274279 | rs507211 | 11:86376739:G:A | *ME3* - lead for Tang et al. with > 3 measurements<sup>5</sup> | Decline |
| rs114923365 | 0.00923 | rs2070600 | 6:46640503:G:A | Random proxy | Null |
| rs10502207 | 0.25112 | rs3741240 | 11:115469253:C:T | Random proxy | Null |
| rs112409184 | 0.098523 | rs4077833 | 15:41457199:G:A | Random proxy | Null |
| rs682254 | 0.214009 | rs507211 | 11:107556022:T:G | Random proxy | Null |
| rs10938125 | 0.475881 | rs6537292 | 4:75372553:C:G | Random proxy | Null |
| rs4304998 | 0.358196 | rs8040868 | 15:39044250:G:A | Random proxy | Null |

## Discussion

In this study, we evaluated 27 longitudinal models of lung function decline through simulation studies under different causal scenarios and subsequently applied a subset of models to data from 58,083 individuals across 13 cohorts, with a maximum meta-analysis sample size of 48,053. We systematically compared model performance across a range of assumptions, effect sizes, and model settings, and examined how different specifications of time and outcome influenced the analysis of FEV_1_ decline. We also applied representative models to real cohort data to characterize smoking effects and evaluate previously reported genetic associations with FEV_1_ or FEV_1_ decline. Overall, this study offers evidence-based guidance for modeling longitudinal lung function in genetic studies.

Power and control of Type I error rate are paramount. In simulation studies, we observed that GEE models with robust SEs controlled Type I error rates across tested models when the working correlation structure was appropriately specified, but not substantially better than most LME models. We also noted markedly inflated Type I error for LME models that included only a random intercept when the underlying data included random slopes. Robust SEs helped protect against inflated Type I error under this type of model misspecification in LME. Of note, models using FEV_1_ slopes as outcome (LME 15, LME 16, and GEE 11) were usually least powerful among all the models considered. When slope was used as the outcome, the GEE slope model seemed to have slightly higher power than the LME slope models. In general, we found that model choice had a substantial impact on power, with LME models being substantially more powerful than GEEs. This may partly reflect the fact that the data were simulated under a mixed-effects model and retained the irregular visit pattern observed in the FHS population, both of which may have favored LME over GEE. However, as the visit pattern in FHS is generally representative of many cohort studies, this feature likely reflects a realistic study design.

Overall, our simulation findings support the use of LME models for identifying genetic variants associated with FEV_1_ decline based on direct longitudinal FEV_1_ measurements rather than derived slopes, with robust SEs used when necessary. The results also suggest that a linear time specification may be adequate for testing genetic variant effects on decline even when decline over time is nonlinear, as incorporating more complex time terms improved model fit (AIC) without meaningfully increasing statistical power. Additionally, we note that there are no easily implementable tools to apply robust SEs to LME models in a GWAS-scale analysis, highlighting a potential area for software development.

Our additional power calculations indicate that while Tang et al.^5^ and other studies of over 50,000 participants^26^ are well powered to detect an effect size of 2.09 mL/year at an allele frequency of 0.2, larger studies are needed to detect variants with either a lower allele frequency or lower effect size that may contribute to the observed heritability. For example, the same effect size of 2.09 mL/year with 0.01 allele frequency requires sample sizes exceeding 120,000 individuals, which is far larger than current studies. A recent study in the Lifelines cohort identified a rare variant with evidence for replication in a second Dutch cohort^57^. Our findings underscore the need to collaborate across global cohorts to identify genetic determinants of FEV_1_ decline.

Our preliminary analysis using real cohort data showed that specifying smoking status as time-fixed in the fixed effects consistently improved model fit in the regular LME models, suggesting that lung function is better explained by long-term smoking patterns than by smoking status at each visit. The preferred residual variance grouping, however, depended on cohort-specific characteristics such as age, length of follow-up, number of visits, and the proportion of individuals with inconsistent smoking status. Because these characteristics varied together, determining which of them drive the preferred grouping requires further investigation. Nevertheless, our findings suggest that cohort-specific model specifications may be necessary to account for these differences. Our main analysis, which included datasets with both long and short follow-up periods, was consistent with recent findings of Lundquist et al. that longer follow-up time is important to identify individuals with rapid FEV_1_ decline^58^. We tested three SNPs that were previously associated with FEV_1_ decline; for rs507211 in *ME3*, after excluding cohorts in Tang et al.^5^ the estimates were attenuated and no longer statistically significant after multiple-testing correction.

Strengths of our study included the use of both simulated and real FEV_1_ data, extensive model testing and comparison, evaluation of multiple model types and configurations, and validation across diverse international cohorts. Recently, Wiegrebe et al.^59^ reported similar findings for kidney function decline, including inflated Type I error with intercept-only models, limited benefit from quadratic time terms for most variants, and favorable performance of models with random intercepts and slopes. Our study confirms many of these findings in a physiologic (as opposed to laboratory test) measure of respiratory health, and extends these comparisons by additionally evaluating simulation scenarios in which variants affected baseline FEV_1_ only, comparing model-based and robust SEs, and evaluating GEE alongside LME models. Our analysis of the impact of smoking status (time-fixed versus time-varying) on model performance provides additional valuable information. Furthermore, we account for heteroskedasticity through residual variance grouping, which has often been overlooked in previous studies. Together, the consistency of findings across kidney and lung function phenotypes suggests that our modeling recommendations may extend to longitudinal traits beyond FEV_1_.

Several limitations remain. To reflect variation in individual decline trajectories, the simulated data were generated from a mixed-effects model, which favors LMEs. While our results did not support the use of a more complex quadratic term, it is important to note that the quadratic effect in our simulations was small and that SNP effects were assumed to influence only the linear rate of decline. Previous studies have modeled more complex lung function trajectories or variability^8,60^. In real data analyses, we did not model comorbidities or other covariates, or additional interactions with time. Our analysis was based on FEV_1_ as a standard measure of decline, though recent studies suggest FEV_1_/FVC has greater heritability^26^ and that lower FEV_1_/FVC may better correlate with mortality risk than FEV_1_^61^. Furthermore, we did not address issues of competing risks of mortality, nor issues of pleiotropy for decline and baseline. Finally, although lung function declines with age, the timing of disease onset is often unknown. Study enrollment may be a poor surrogate for disease onset because genetic and environmental risk factors operate on different timescales. A detailed analysis on this issue has been recently published^27^.

In conclusion, our findings support the use of LME models with direct longitudinal FEV_1_ measurements for genetic studies of lung function decline, particularly when visits are irregular and individual trajectories vary. We suggest using time-fixed smoking status as a fixed-effect covariate and considering heterogeneous residual variance grouping. Note that a linear time specification is likely sufficient for testing variant effects on decline, and robust SEs may be used when necessary. Full results from this study provide practical guidance for improving the reliability of genetic discovery using longitudinal lung function data. Future research is needed to assess the generalizability of our findings to other data types, including omics data beyond genetic variation, and to evaluate whether these approaches can help identify actionable factors and biological pathways for intervention.

## Data availability

Individual-level data from the participating cohorts are not publicly available because of data-use agreements and participant privacy protections, but can be requested from each study through its own access procedures. Meta-analysis results are provided in the Supplementary Tables, and the analysis code is available at https://github.com/zjwlucy/Decline_Package.

