## Supplementary for "Modeling Strategies for Genetic Association Studies of Lung Function Decline: Insights from Longitudinal Cohort Data"

### Funding and Acknowledgments

#### CARDIA

The CARDIA study is supported by contracts 75N92023D00002, 75N92023D00003, 75N92023D00004, 75N92023D00005, and 75N92023D00006 from the National Heart, Lung, and Blood Institute (NHLBI). GWAS genotyping was funded as part of the NHLBI Candidate-gene Association Resource (N01-HC65226) and the NHGRI Gene Environment Association Studies (GENEVA) (U01-HG004729, U01-HG04424, and U01-HG004446).

#### CHS

This research was supported by contracts HHSN268201200036C, HHSN268200800007C, HHSN268201800001C, N01HC55222, N01HC85079, N01HC85080, N01HC85081, N01HC85082, N01HC85083, N01HC85086, 75N92021D00006, and grants U01HL080295, U01HL130114 and R01HL172803 from the National Heart, Lung, and Blood Institute (NHLBI), with additional contribution from the National Institute of Neurological Disorders and Stroke (NINDS). Additional support was provided by R01AG023629 from the National Institute on Aging (NIA). A full list of principal CHS investigators and institutions can be found at CHS-NHLBI.org. This manuscript is the result of funding in whole or in part by the National Institutes of Health (NIH). It is subject to the NIH Public Access Policy. Through acceptance of this federal funding, the NIH has been given a right to make this manuscript publicly available in PubMed Central upon the Official Date of Publication, as defined by the NIH. The content is solely the responsibility of the authors and does not necessarily represent the official views of the NIH.

#### COPDGene

**COPDGene Phase 3 Grant Support and Disclaimer**

The COPDGene study (NCT00608764) is supported by grants from the NHLBI (U01HL089897 and U01HL089856), by NIH contract 75N92023D00011.

**COPD Foundation Funding**

COPDGene is also supported by the COPD Foundation through contributions made to an Industry Advisory Board that has included AstraZeneca, Bayer Pharmaceuticals, Boehringer- Ingelheim, Genentech, GlaxoSmithKline, Novartis, Pfizer, and Sunovion.

**COPDGene® Investigators – Core Units**

*Administrative Center*: James D. Crapo, MD (PI); Edwin K. Silverman, MD, PhD (PI); Irina Petrache, MD (PI); Barry J. Make, MD; Elizabeth A. Regan, MD, PhD

*Genetic Analysis Center*: Terri H. Beaty, PhD; Peter J. Castaldi, MD, MSc; Michael H. Cho, MD, MPH; Dawn L. DeMeo, MD, MPH; Adel El Boueiz, MD, MMSc; Marilyn G. Foreman, MD, MS; Auyon Ghosh, MD; Lystra P. Hayden, MD, MMSc; Craig P. Hersh, MD, MPH; Jacqueline Hetmanski, MS; Brian D. Hobbs, MD, MMSc; John E. Hokanson, MPH, PhD; Wonji Kim, PhD; Nan Laird, PhD; Christoph Lange, PhD; Sharon M. Lutz, PhD; Merry-Lynn McDonald, PhD; Dmitry Prokopenko, PhD; Matthew Moll, MD, MPH; Jarrett Morrow, PhD; Dandi Qiao, PhD; Elizabeth A. Regan, MD, PhD; Aabida Saferali, PhD; Phuwanat Sakornsakolpat, MD; Edwin K. Silverman, MD, PhD; Emily S. Wan, MD; Jeong Yun, MD, MPH

*Imaging Center*: Juan Pablo Centeno; Jean-Paul Charbonnier, PhD; Harvey O. Coxson, PhD; Craig J. Galban, PhD; MeiLan K. Han, MD, MS; Eric A. Hoffman, Stephen Humphries, PhD; Francine L. Jacobson, MD, MPH; Philip F. Judy, PhD; Ella A. Kazerooni, MD; Alex Kluiber; David A. Lynch, MB; Pietro Nardelli, PhD; John D. Newell, Jr., MD; Aleena Notary; Andrea Oh, MD; Elizabeth A. Regan, MD, PhD; James C. Ross, PhD; Raul San Jose Estepar, PhD; Joyce Schroeder, MD; Jered Sieren; Berend C. Stoel, PhD; Juerg Tschirren, PhD; Edwin Van Beek, MD, PhD; Bram van Ginneken, PhD; Eva van Rikxoort, PhD; Gonzalo Vegas Sanchez- Ferrero, PhD; Lucas Veitel; George R. Washko, MD; Carla G. Wilson, MS;

*PFT QA Center, Salt Lake City, UT*: Robert Jensen, PhD

*Data Coordinating Center and Biostatistics*, *National Jewish Health, Denver, CO*: Douglas Everett, PhD; Jim Crooks, PhD; Katherine Pratte, PhD; Matt Strand, PhD; Carla G. Wilson, MS

*Epidemiology Core*, *University of Colorado Anschutz Medical Campus, Aurora, CO*: John E. Hokanson, MPH, PhD; Erin Austin, PhD; Gregory Kinney, MPH, PhD; Sharon M. Lutz, PhD; Kendra A. Young, PhD

*Mortality Adjudication Core:* Surya P. Bhatt, MD; Jessica Bon, MD; Alejandro A. Diaz, MD, MPH; MeiLan K. Han, MD, MS; Barry Make, MD; Susan Murray, ScD; Elizabeth Regan, MD; Xavier Soler, MD; Carla G. Wilson, MS

*Biomarker Core*: Russell P. Bowler, MD, PhD; Katerina Kechris, PhD; Farnoush Banaei- Kashani, PhD

**COPDGene® Investigators – Clinical Centers**

*Ann Arbor VA:* Jeffrey L. Curtis, MD; Perry G. Pernicano, MD

*Baylor College of Medicine, Houston, TX*: Nicola Hanania, MD, MS; Mustafa Atik, MD; Aladin Boriek, PhD; Kalpatha Guntupalli, MD; Elizabeth Guy, MD; Amit Parulekar, MD;

*Brigham and Women’s Hospital, Boston, MA*: Dawn L. DeMeo, MD, MPH; Craig Hersh, MD, MPH; Francine L. Jacobson, MD, MPH; George Washko, MD

*Columbia University, New York, NY*: R. Graham Barr, MD, DrPH; John Austin, MD; Belinda D’Souza, MD; Byron Thomashow, MD

*Duke University Medical Center, Durham, NC*: Neil MacIntyre, Jr., MD; H. Page McAdams, MD; Lacey Washington, MD

*HealthPartners Research Institute, Minneapolis, MN*: Charlene McEvoy, MD, MPH; Joseph Tashjian, MD

*Johns Hopkins University, Baltimore, MD*: Robert Wise, MD; Robert Brown, MD; Nadia N. Hansel, MD, MPH; Karen Horton, MD; Allison Lambert, MD, MHS; Nirupama Putcha, MD, MHS

*Lundquist Institute for Biomedical Innovation at Harbor UCLA Medical Center, Torrance, CA*: Richard Casaburi, PhD, MD; Alessandra Adami, PhD; Matthew Budoff, MD; Hans Fischer, MD; Janos Porszasz, MD, PhD; Harry Rossiter, PhD; William Stringer, MD

*Michael E. DeBakey VAMC, Houston*, *TX*: Amir Sharafkhaneh, MD, PhD; Charlie Lan, DO *Minneapolis VA:* Christine Wendt, MD; Brian Bell, MD; Ken M. Kunisaki, MD, MS

*Morehouse School of Medicine, Atlanta, GA*: Eric L. Flenaugh, MD; Hirut Gebrekristos, PhD; Mario Ponce, MD; Silanath Terpenning, MD; Gloria Westney, MD, MS

*National Jewish Health, Denver, CO*: Russell Bowler, MD, PhD; David A. Lynch, MB *Reliant Medical Group, Worcester, MA*: Richard Rosiello, MD; David Pace, MD

*Temple University, Philadelphia, PA:* Gerard Criner, MD; David Ciccolella, MD; Francis Cordova, MD; Chandra Dass, MD; Gilbert D’Alonzo, DO; Parag Desai, MD; Michael Jacobs, PharmD; Steven Kelsen, MD, PhD; Victor Kim, MD; A. James Mamary, MD; Nathaniel Marchetti, DO; Aditi Satti, MD; Kartik Shenoy, MD; Robert M. Steiner, MD; Alex Swift, MD; Irene Swift, MD; Maria Elena Vega-Sanchez, MD

*University of Alabama, Birmingham, AL:* Mark Dransfield, MD; William Bailey, MD; Surya P. Bhatt, MD; Anand Iyer, MD; Hrudaya Nath, MD; J. Michael Wells, MD

*University of California, San Diego, CA*: Douglas Conrad, MD; Xavier Soler, MD, PhD; Andrew Yen, MD

*University of Iowa, Iowa City, IA*: Alejandro P. Comellas, MD; Karin F. Hoth, PhD; John Newell, Jr., MD; Brad Thompson, MD

*University of Michigan, Ann Arbor, MI:* MeiLan K. Han, MD MS; Ella Kazerooni, MD MS; Wassim Labaki, MD MS; Craig Galban, PhD; Dharshan Vummidi, MD

*University of Minnesota, Minneapolis, MN*: Joanne Billings, MD; Abbie Begnaud, MD; Tadashi Allen, MD

*University of Pittsburgh, Pittsburgh, PA*: Frank Sciurba, MD; Jessica Bon, MD; Divay Chandra, MD, MSc; Joel Weissfeld, MD, MPH

*University of Texas Health, San Antonio, San Antonio, TX*: Antonio Anzueto, MD; Sandra Adams, MD; Diego Maselli-Caceres, MD; Mario E. Ruiz, MD; Harjinder Singh

#### ECLIPSE

The ECLIPSE study was funded by GlaxoSmithKline (GSK). (GSK Study Code SCO104960, ClinicalTrials.gov ID NCT00292552)

#### FHS

The Framingham Heart Study is conducted and supported by the National Heart, Lung, and Blood Institute (NHLBI) in collaboration with Boston University (Contract No. N01-HC-25195, HHSN268201500001I and 75N92019D00031).

#### KOGES

Korean Genome and Epidemiology Study (KoGES)

This study was provided with biomedical and research resource, containing genetic and health information CODA (Clinical & Omics Data Archive), the Agency for Disease Control and Prevention, Republic of Korea (CODA_S2500024-01).

#### KORA

KORA Funding

The KORA study was initiated and financed by the Helmholtz Zentrum München – German Research Center for Environmental Health, which is funded by the German Federal Ministry of Research, Technology and Space (BMFTR) and by the State of Bavaria. Data collection in the KORA study is done in cooperation with the University Hospital of Augsburg.

**KORA Acknowledgement**

We thank all participants for their long-term commitment to the KORA study, the staff for data collection and research data management and the members of the KORA Study Group (https://www.helmholtz-munich.de/en/epi/cohort/kora) who are responsible for the design and conduct of the study.

All participants provided written informed consent and the study methods were approved by the responsible ethics committee of the Bavarian Chamber of Physicians. The KORA study was initiated and financed by the Helmholtz Zentrum München – German Research Center for Environmental Health, which is funded by the German Federal Ministry of Research, Technology and Space (BMFTR) and by the State of Bavaria. Data collection in the KORA study is done in cooperation with the University Hospital of Augsburg.

#### Lifelines

The authors acknowledge the services of the Lifelines Cohort Study, the contributing research centres delivering data to Lifelines and all the study participants.

The Lifelines initiative has been made possible by subsidy from the Dutch Ministry of Health, Welfare and Sport, the Dutch Ministry of Economic Affairs, the University Medical Center Groningen (UMCG), University of Groningen and the Provinces in the North of the Netherlands (Drenthe, Friesland, Groningen).

#### Lovelace

The Lovelace Smokers Cohort was supported by funding from the State of New Mexico and by institutional funds.

#### MESA

The Multi-Ethnic Study of Atherosclerosis (MESA) and the MESA SHARe project are conducted and supported by the National Heart, Lung, and Blood Institute (NHLBI) in collaboration with MESA investigators. The MESA Lung Study is supported by R01-HL077612 and R01-HL093081. Support for MESA is provided by contracts 75N92025D00022, 75N92020D00001, HHSN268201500003I, N01-HC-95159, 75N92025D00026, 75N92020D00005, N01-HC-95160, 75N92020D00002, N01-HC-95161, 75N92025D00024, 75N92020D00003, N01-HC-95162, 75N92025D00027, 75N92020D00006, N01-HC-95163, 75N92025D00025, 75N92020D00004, N01-HC-95164, 75N92025D00028, 75N92020D00007, N01-HC-95165, N01-HC-95166, N01-HC-95167, N01-HC-95168 and N01-HC-95169 from the National Heart, Lung, and Blood Institute, and by grants UL1-TR-000040, UL1-TR-001079, and UL1-TR-001420 from the National Center for Advancing Translational Sciences (NCATS). Funding for SHARe genotyping was provided by NHLBI Contract N02-HL-64278. Genotyping was performed at Affymetrix (Santa Clara, California, USA) and the Broad Institute of Harvard and MIT (Boston, Massachusetts, USA) using the Affymetrix Genome-Wide Human SNP Array 6.0. The authors thank the other investigators, the staff, and the participants of the MESA study for their valuable contributions. A full list of participating MESA investigators and institutions can be found at http://www.mesa-nhlbi.org [mesa-nhlbi.org]. This paper has been reviewed and approved by the MESA Publications and Presentations Committee.

#### Rotterdam

The Rotterdam Study is funded by Erasmus Medical Center and Erasmus University, Rotterdam,

Netherlands Organization for the Health Research and Development (ZonMw), the Research Institute for Diseases in the Elderly (RIDE), the Ministry of Education, Culture and Science, the Ministry for Health, Welfare and Sports, the European Commission (DG XII), and the Municipality of Rotterdam. The generation and management of GWAS genotype data for the Rotterdam Study (RS I, RS II, RS III) was executed by the Human Genotyping Facility of the Genetic Laboratory of the Department of Internal Medicine, Erasmus MC, Rotterdam, The Netherlands. The GWAS datasets were supported by the Netherlands Organisation of Scientific Research NWO Investments (nr. 175.010.2005.011, 911-03-012), the Genetic Laboratory of the Department of Internal Medicine, Erasmus MC, the Research Institute for Diseases in the Elderly (014-93-015; RIDE2), the Netherlands Genomics Initiative (NGI)/Netherlands Organisation for Scientific Research (NWO) Netherlands Consortium for Healthy Aging (NCHA), project nr. 050-060-810. The generation and management of spirometric data was supported by FWO project G035014N.

#### SHIP

The SHIP study is part of the Community Medicine Research net of the University of Greifswald, Germany, which is funded by the Federal Ministry of Education and Research (grants no. 01ZZ9603, 01ZZ0103, and 01ZZ0403), the Ministry of Cultural Affairs as well as the Social Ministry of the Federal State of Mecklenburg-West Pomerania, and the network ‘Greifswald Approach to Individualized Medicine (GANI_MED)’ funded by the Federal Ministry of Education and Research (grant 03IS2061A). Genome-wide data were supported by the Federal Ministry of Education and Research (grant no. 03ZIK012) and a joint grant from Siemens Healthcare, Erlangen, Germany and the Federal State of Mecklenburg- West Pomerania.

#### Seoul National University Hospital Health Study (SNUH)

This work was supported by the National Research Foundation of Korea (NRF) grant funded by the Korea government (MSIT)(RS-2024-00346850).

**SPIROMETA**

The research of the SpiroMeta consortium (including KORA and SHIP) was supported by Wellcome Trust Discovery Award (WT225221/Z/22/Z), the NIHR Leicester Biomedical Research Centre and an NIHR Senior Investigator Award to M.D.T. The views expressed are those of the author(s) and not necessarily those of the NIHR or the Department of Health and Social Care.

### Individual Cohort Information

The **Coronary Artery Risk Development in Young Adults (CARDIA)**^1^ study is a multi-center, longitudinal study initiated in 1985 to investigate the development of cardiovascular disease in young adults aged 18-30 at baseline. Lung function tests (FEV_1_ and FVC) were conducted at baseline and during follow-up visits at years 0, 2, 5, 10, and 20, totaling 5 PFTs per participant. It examines lifestyle factors such as diet, smoking, and physical activity, as well as genetic and environmental influences on long-term health outcomes. Genetic data were obtained using the Affymetrix Genome-Wide Human SNP Array 6.0, with imputation performed using the TOPMed freeze 8 reference panel.

The **Cardiovascular Health Study (CHS)**^2^ is a cohort designed to investigate risk factors for coronary heart disease and stroke among adults aged 65 years and older. Conducted across four field centers, the study initially recruited a predominantly European ancestry cohort of 5,201 individuals in 1989-1990 from random samples of Medicare eligibility lists. In 1992-1993, an additional cohort of 687 predominantly African-American participants was enrolled, resulting in a total sample size of 5,888. Blood samples were collected at baseline, and DNA was extracted for genetic analysis when available. Genotyping was performed at the General Clinical Research Center’s Phenotyping/Genotyping Laboratory at Cedars-Sinai using the Illumina 370CNV BeadChip for European ancestry participants (in 2007) and the Illumina HumanOmni1-Quad_v1 BeadChip for African-American participants (in 2010). European ancestry participants with pre-existing coronary heart disease, congestive heart failure, peripheral vascular disease, valvular heart disease, stroke, transient ischemic attack, or missing DNA were excluded. Imputation was conducted using the Michigan imputation server with the HRC r1.1 2016 reference panel, and single nucleotide polymorphisms (SNPs) with an allele dosage variance of ≤0.01 were excluded. Pulmonary function measurements were taken during the 1989-1990 baseline exam for the first cohort and during the 1993-1994 baseline exam for the second cohort. The study was approved by institutional review boards at each field center, and all participants provided informed consent, including consent for the use of genetic data in cardiovascular disease research.

The **Genetic Epidemiology of COPD Study (COPDGene)**^3^ is a multicenter observational cohort primarily composed of smokers with and without COPD. Participants included individuals with a history of at least 10 pack-years of smoking, with the exception of a smaller group of non-smoking controls, who were not included in the analyses for this study. Pulmonary function tests were conducted at baseline enrollment as well as at 5-, 10-, and 15-year follow-up visits. Genotyping was carried out using the Illumina HumanOmniExpress array, and genotyping for the Z and S alleles was performed for all participants. Those with severe alpha-1 antitrypsin deficiency were excluded from the study. Imputation was conducted using the Michigan Imputation Server, applying the Haplotype Reference Consortium panel for white participants and the 1000 Genomes Phase I v3 Cosmopolitan reference panel for African American participants. Variants with an imputation quality score (r²) ≤ 0.3 were excluded from further analysis.

The **Evaluation of COPD Longitudinally to Identify Predictive Surrogate Endpoints (ECLIPSE)**^4^ study is a case-control cohort comprising smokers aged 40-75 years with a history of at least 10 pack-years of smoking and no other respiratory diseases. Pulmonary function tests were conducted at enrollment and repeated every 6 months over a 3-year follow-up period. For this study, participants were assigned fixed smoking status at baseline. Genotyping was performed using the Illumina HumanHap 550 V3 platform. Participants and genetic markers with a call rate below 95% were excluded from the study. Imputation was carried out using the Michigan Imputation Server with the Haplotype Reference Consortium reference panel.

The **Framingham Heart Study (FHS)**^5,6^ began in 1948 with the recruitment of 5209 men and women, aged 28 to 62, from a systematic sample of households in Framingham, Massachusetts, about 20 miles west of Boston. Many households included spouse pairs (1644 pairs), and the study aimed to follow participants for the development of cardiovascular disease to evaluate risk factors and their interactions. Original Cohort participants have been examined every two years since. In 1971, **the Offspring Cohort**, consisting of 5124 men and women who were adult children or spouses of Original Cohort members, was recruited and examined every 4 to 8 years. This cohort was recruited without regard to phenotypes, drawing from 310 large families, including offspring of spouse pairs, offspring spouses, and offspring of singleton Original Cohort. DNA collection began in the late 1980s and early 1990s, primarily among Offspring participants as many Original Cohort members were deceased. Overall, 99.7% of all FHS participants were self-reported White. Spirometry was performed at Offspring exams 3, 5-9. For all exams, the Collins Survey II water-sealed spirometers were implemented. Affymetrix GeneChip Human Mapping 500K Array and the 50K Human Gene Focused Panel results for 9274 unique FHS participants, including 1529 original cohorts, 3753 offspring, 99 offspring spouses, and 3893 third generation participants. Imputation performed using the TOPMed reference panel.

The **Korean Genome and Epidemiology Study (KoGES)**^7^ is a prospective cohort study investigating genetic and environmental factors influencing chronic diseases, including respiratory diseases, in Korean adults. Spirometry was conducted at baseline and during periodic follow-ups, totaling up to 7 PFTs per participant. It includes health questionnaires, genetic data, and pulmonary function tests. Genetic data were generated using the Korea Biobank Array (KoreanChip) and imputed using the 1000 Genomes Project Phase 3 and Korean Reference Genome panels. The imputation quality threshold was r² ≥ 0.8.

The **Cooperative Health Research in the Region of Augsburg (KORA)**^8^ is a German cohort study exploring risk factors for chronic diseases, including cardiovascular and respiratory conditions, in residents of Augsburg and surrounding areas. Spirometry was conducted at baseline and in follow-up visits every 3 years, with up to 3 PFTs per participant. It collects genetic, lifestyle, and clinical data, including lung function tests. Genotyping was performed using the Affymetrix Axiom array. Imputation was based on the Haplotype Reference Consortium (r1.1, April 2016) panel through the Michigan Imputation Server.

The **Lifelines Cohort Study (Lifelines)**^9^ is a multi-disciplinary prospective population-based cohort study examining in a unique three-generation design the health and health-related behaviours of 167,729 persons living in the North of the Netherlands. It employs a broad range of investigative procedures in assessing the biomedical, socio-demographic, behavioural, physical and psychological factors which contribute to the health and disease of the general population, with a special focus on multi-morbidity and complex genetics. For the **Lifelines Cohort Study (using Affymetrix genotyping) (Lifelines [Affy])**, spirometry was conducted at baseline, and participants are followed every 5 years, with up to 3 PFTs per participant to date. Affymetrix genotyping was used for detailed genetic analysis. Imputation was performed using the Haplotype Reference Consortium panel, with variants retained based on r² ≥ 0.3. The **Lifelines Cohort Study (using CytoSNP genotyping) (Lifelines [CytoSNP])** is a subset of the Lifelines cohort using CytoSNP genotyping to enhance genetic resolution. Spirometry and follow-up schedules are the same as those of Lifelines [Affy], with up to 3 PFTs per participant to date. It retains the same goals as the Affy-genotyped cohort, focusing on respiratory and chronic disease risks. Genetic imputation was performed using Beagle v3.1.0^10^ with the HapMap Phase 2 CEU reference panel (release 24, build 36)^11,12^, with an imputation threshold of r² ≥ 0.3.

The **Lovelace Smokers Cohort (Lovelace)**^13^ is a cohort of current and former smokers designed to investigate the genetic and environmental determinants of smoking-related diseases, including COPD. Spirometry was conducted at baseline and repeated every 1-2 years. The study emphasizes identifying markers of disease progression in smokers. DNA samples for the Lovelace Smokers Cohort (LSC) were genotyped at two different timepoints. The first 1197 study participants were genotyped using the Illumina HumanOmni2.5-4v1-H BeadChip. Another group of 565 LSC study participants was genotyped using the Illumina Infinium Global Screening Array v3.0 later. Genotypes were processed using the Illumina Genotyping Array pipeline version 1.11.5, and VCF files were generated from GTC files using GtcToVcf. For both dataset, genotype imputation was performed using the Michigan Imputation Server, and variants with imputation r² ≥ 0.8 were retained.

The **Multi-Ethnic Study of Atherosclerosis (MESA)**^14^ is a longitudinal study of subclinical cardiovascular disease and risk factors that predict progression to clinically overt cardiovascular disease or progression of the subclinical disease. Between 2000 and 2002, MESA recruited 6,814 men and women 45 to 84 years of age from Forsyth County, North Carolina; New York City; Baltimore; St. Paul, Minnesota; Chicago; and Los Angeles. Baseline exclusion criteria were clinical cardiovascular disease, weight exceeding 136 kg (300 lb.), pregnancy, and impediment to long-term participation. The MESA Lung Study performed spirometry at Exams 3, 4, 5 and 6 following the 2005 ATS/ERS guidelines in a subset of the MESA Study^15^. The longitudinal analyses presented in the current manuscript are restricted to 2,284 participants with spirometry available from at least two time points and genetic data available. Total follow-up times of included individuals ranged from 4-14 (median 10) years. Genotyping was conducted at Affymetrix (Santa Clara, California, USA) and the Broad Institute of Harvard and MIT (Boston, Massachusetts, USA) using the Affymetrix Genome-Wide Human SNP Array 6.0. Genotype quality control for these data included filter on SNP level call rate < 95%, individual level call rate < 95%, heterozygosity > 53%. Genome-wide imputation was conducted separately within each race/ethnic group for MESA (White, Chinese, African American and Hispanic) using the Michigan Imputation Server with the TOPMed Reference panel. All participants provided informed consent and the protocols of MESA were approved by the IRBs of collaborating institutions and the National Heart, Lung and Blood Institute.

The **Rotterdam study (RS)**^16^ is a prospective, population-based cohort conducted in a suburb of Rotterdam, Netherlands, aimed at investigating chronic diseases in aging populations. The first cohort (RS-I), initiated in 1990, enrolled 7,983 participants aged 55 years and older. The second cohort (RS-II) began in 2000, followed by the third cohort (RS-III), which included 3,932 participants aged 45 years and older and was recruited in 2006. After genotyping quality control, data from 6,291 participants in RS-I, 2,157 participants in RS-II, and 3,048 participants in RS-III were retained for analysis.

The **Study of Health in Pomerania (SHIP)**^17,18^ is a prospective longitudinal population-based cohort study in Mecklenburg-Western Pomerania assessing the prevalence and incidence of common diseases and their risk factors. SHIP encompasses two independent cohorts **SHIP-START** and **SHIP-TREND**. A total of 4,308 participants were recruited between 1997 and 2001 in the SHIP cohort. Between 2008 and 2012 a total of 4,420 participants were recruited in the SHIP-TREND cohort. Individuals were invited to the SHIP study center for a computer-assisted personal interviews and extensive physical examinations. The study protocol was approved by the medical ethics committee of the University of Greifswald. Oral and written informed consent was obtained from each of the study participants.

Genome-wide SNP-typing was performed using the Affymetrix Genome-Wide Human SNP Array 6.0 (SHIP-START samples), the Illumina Infinium HumanOmni2.5 BeadChip, or the Illumina Infinium Global Screening Array (SHIP-TREND samples). Array processing was carried out in accordance with the manufacturer’s standard recommendations. Genotypes were determined using the Birdseed2 clustering algorithm for SHIP-START, GenomeStudio Genotyping Module v1.0, and GenomeStudio 2.0 Genotyping Module (GenCall) for SHIP-TREND.

The **Seoul National University Hospital Health Study (SNUH)**^19^ is a hospital-based cohort of participants undergoing health screening in South Korea, aimed at investigating chronic disease, including respiratory conditions. Spirometry was conducted at baseline and during follow-ups at varying intervals, yielding up to 13 PFTs per participant. Data collection includes genotypes, lung function, biomarkers, and detailed health histories. Genotyping was conducted using the Affymetrix Axiom Korean Chip v1.0 platform, and imputation was performed with the 1000 Genomes Project panel. Variants with imputation quality scores of r² ≥ 0.5 were retained for analysis.

### Supplementary Methods

#### Simulation – simulated data and decline trajectories

Simulated datasets were generated using the visit pattern from the Framingham study Offspring cohort, including observations from 3,258 individuals. Subject-specific FEV_1_ trajectories were created from linear or quadratic decline patterns with random intercepts and slopes drawn from a bivariate normal distribution. Most values used for simulation (described below) were derived from FHS data, with some adjustments to avoid effect sizes that would lead to negative FEV_1_ values. In the linear decline setting, the mean intercept and slope were 3 and -0.018, respectively. In the nonlinear decline setting, the mean intercept and slope were 3.25 and -0.0115, with an additional fixed quadratic term of time (effect size = -0.00019). The random-effects components had an intercept variance of 0.18, slope variance of 0.000131, and intercept × slope covariance of -0.00064. Residual error variance was set to 0.021, with within-subject correlation following an AR(1) structure with parameter 0.7.

Genotypes were simulated under Hardy-Weinberg equilibrium for a common variant with minor allele frequency 0.2. To reflect heterogeneous longitudinal patterns, subjects were assigned to seven decline groups (trajectories). The causal SNP effect was introduced either through lung function decline only (for power evaluation), baseline FEV_1_ only, or no effect (for type I error evaluation). In the SNP-affecting-slope setting, the per-allele SNP interaction effect was set to be -0.00099 in the linear decline pattern and -0.0006325 in the non-linear decline pattern. When SNP affected baseline only, the effect size was -0.025 per allele.

To reflect heterogeneity in the underlying lung function trajectories, each subject was assigned to one of seven trajectory groups: normal, mild low baseline (lb1), severe low baseline (lb2), mild rapid decline (rd1), severe rapid decline (rd2), combined mild low baseline and mild rapid decline (lbrd1), and combined severe low baseline and severe rapid decline (lbrd2). The low-baseline groups had a decreased FEV_1_ trajectory compared to the normal group, with reductions of 0.125 for lb1/lbrd1 and 0.25 for lb2/lbrd2. The rapid-decline groups had an increased rate of decline (decline at a faster rate) compared to the normal group, with smaller changes in rd1/lbrd1 and larger changes in rd2/lbrd2. Overall, the seven groups represented combinations of normal trajectory, lower baseline lung function, faster decline, or mixture of both. In the simulation and real data applications, the major comparisons included:

(1) Linear vs. nonlinear models
(2) Time vs. age
(3) linear mixed-effects model (LME)^20,21^ vs. generalized estimating equations (GEE)^22^
(4) Modeling longitudinal outcomes vs. slopes of the outcome
(5) Model-based vs. robust standard errors (SEs)
(6) Time-varying vs. time-fixed smoking status (real data application only)

Results shown in the main text were from LME with model-based SEs and GEE with robust SEs. Sensitivity analyses included fitting LME with robust SEs and GEE with model-based SEs, and fitting GEE with different working correlation matrices. Notably, despite using the longer follow up time and repeated measures in the FHS cohort, we were unable to estimate autocorrelation using a quadratic (non-linear) term, and our simulations did not identify a substantial benefit to including a quadratic term even when that was represented in the underlying model.

#### Simulation – fixed-effects specification

In both simulations and cohort analyses, we examined the effects of age and time in study on FEV_1_ decline. The rationale for considering these variables stems from the fact that FEV_1_ naturally declines with normal aging, and the time of disease onset is often unknown. Since the timing of disease onset affects the rate of FEV_1_ decline, understanding the impact of time in study becomes crucial. Time in study is frequently used as a surrogate for time with disease, though this assumption may be misleading. The following equation demonstrates the relationship between age and time on longitudinal studies of FEV_1_ decline:

E(Y) = β₀ + βₐ × Age + βₜ × Time in study

= β₀ + βₐ × (Baseline age + Time in study) + βₜ × Time in study

= β₀ + βₐ × Baseline age + (βₐ + βₜ) × Time in study

This equation accounts for the separate and combined effects of baseline age and time in study on the rate of FEV_1_ decline. More details on this approach have been recently published^23^. Based on this, we designed and compared 27 models in our simulations that differed in model type, fixed-effect specification, and the choice of time variable for random slopes (**Table S1**).

#### Simulation – Model evaluation

In the simulation studies, LME models were fitted using restricted maximum likelihood (REML), and the Akaike information criterion (AIC) was calculated after refitting each model using maximum likelihood (ML).

#### Real data application – preliminary analysis on smoking status

In addition to the main analyses using time-fixed smoking status, we further examined a subset of cohorts with moderate (~8 years) to long (~17–19 years) follow-up periods to assess the impact of allowing heterogeneity in the within-subject residual variance, using LME models. This was not applicable to GEE models due to the implementation of robust SEs. The combinations of smoking status specifications for the fixed effects and for the residual variance grouping include:

(1) Time-fixed smoking status for fixed effect + time-fixed for residual variance grouping;
(2) Time-fixed smoking status for fixed effect + time-varying for residual variance grouping;
(3) Time-varying smoking status for fixed effect + time-varying for residual variance grouping;
(4) Time-varying smoking status for fixed effect + time-fixed for residual variance grouping.

The implementation was achieved in SAS using PROC MIXED, through the ‘repeated’ statement. Models were fitted by maximum likelihood and compared using the Akaike Information Criterion (AIC). We examined these in two population-based cohorts with more than two decades of follow-up (FHS and CARDIA) and two cohorts with more moderate follow-up times (CHS and MESA; both less than a decade of follow-up).

#### Real data application – meta-analysis

COPDGene and Lovelace were removed from the smoking meta-analyses because they did not have nonsmokers.

### Supplementary Results

#### Performance of GEE models vary under different correlation structures

As part of our sensitivity analysis, GEE models were fitted with unstructured, independence, and exchangeable correlation structures. Results were compared with those from fitting AR(1). Under our simulation design, power to detect a true SNP effect on longitudinal decline varied substantially by working correlation structure for GEE. When the SNP affected slope, models fitted with AR(1) or exchangeable correlation structures consistently had the highest power (around 35% to 45% for most models), whereas the independence and unstructured structures were markedly less powerful (typically around 8% to 15%). When slope was used as the outcome (GEE model 13), power was more similar and robust across different structures. In contrast, under the null scenario with no SNP effect, AR(1), exchangeable, and independence structures generally maintained Type I error close to the nominal 0.05 level. The unstructured structure showed modest inflation, with empirical Type I error rates often around 0.06 to 0.08. A similar pattern was observed when the SNP affected baseline FEV_1_ only.

### Supplementary Figures

#### Figure S1.

Type I error and power for each model from simulation studies under nonlinear decline. Points show the percentage of simulations with P < 0.05 for the SNP term, and error bars show 95% Monte Carlo confidence intervals. The dashed line represents the 5% type I error rate. Simulations were performed for SNPs affecting decline (power) and with no SNP effect (type I error). LME models used naive (model-based) SEs and GEE models used robust SEs. Colors indicate the model type. Shapes indicate the random effect in the LME model: time (+), age (square), intercept (triangle), or none (diamond; including all GEE models). Models that include both SNP × time and SNP × age interaction terms have two separate points (“a” for SNP × age, “b” for SNP × time). Abbreviations: GEE = generalized estimating equations; LME = linear mixed-effects; SNP = single nucleotide polymorphism; SE = standard error.

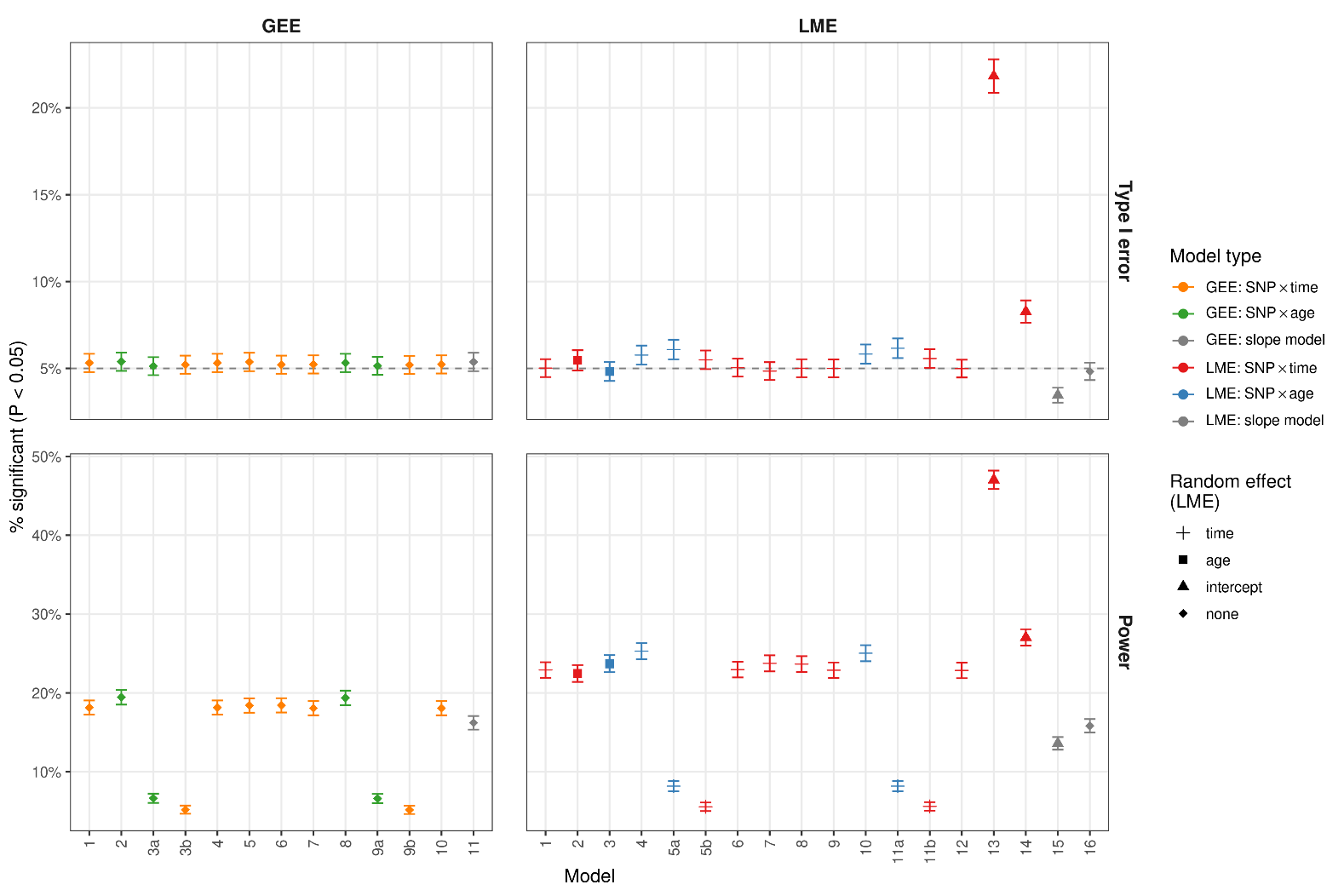

#### Figure S2.

Empirical type I error (y-axis) and power (x-axis) for all models evaluated in the simulations under the **nonlinear decline** scenario. Colors represent different models. Squares indicate LME models (including LME 16, which is LM in simulation) and circles indicate GEE models. Filled shapes represent slope models. Models that include both SNP × time and SNP × age interaction terms have two separate points (“a” for SNP × age, “b” for SNP × time). LME model 13 is not shown because its type I error with naive SEs exceeded 20%. The dashed line indicates 5% type I error rate. Similar results were observed under linear decline. Abbreviations: LME = linear mixed-effects; LM = linear model; GEE = generalized estimating equations; SNP = single nucleotide polymorphism; SE = standard error.

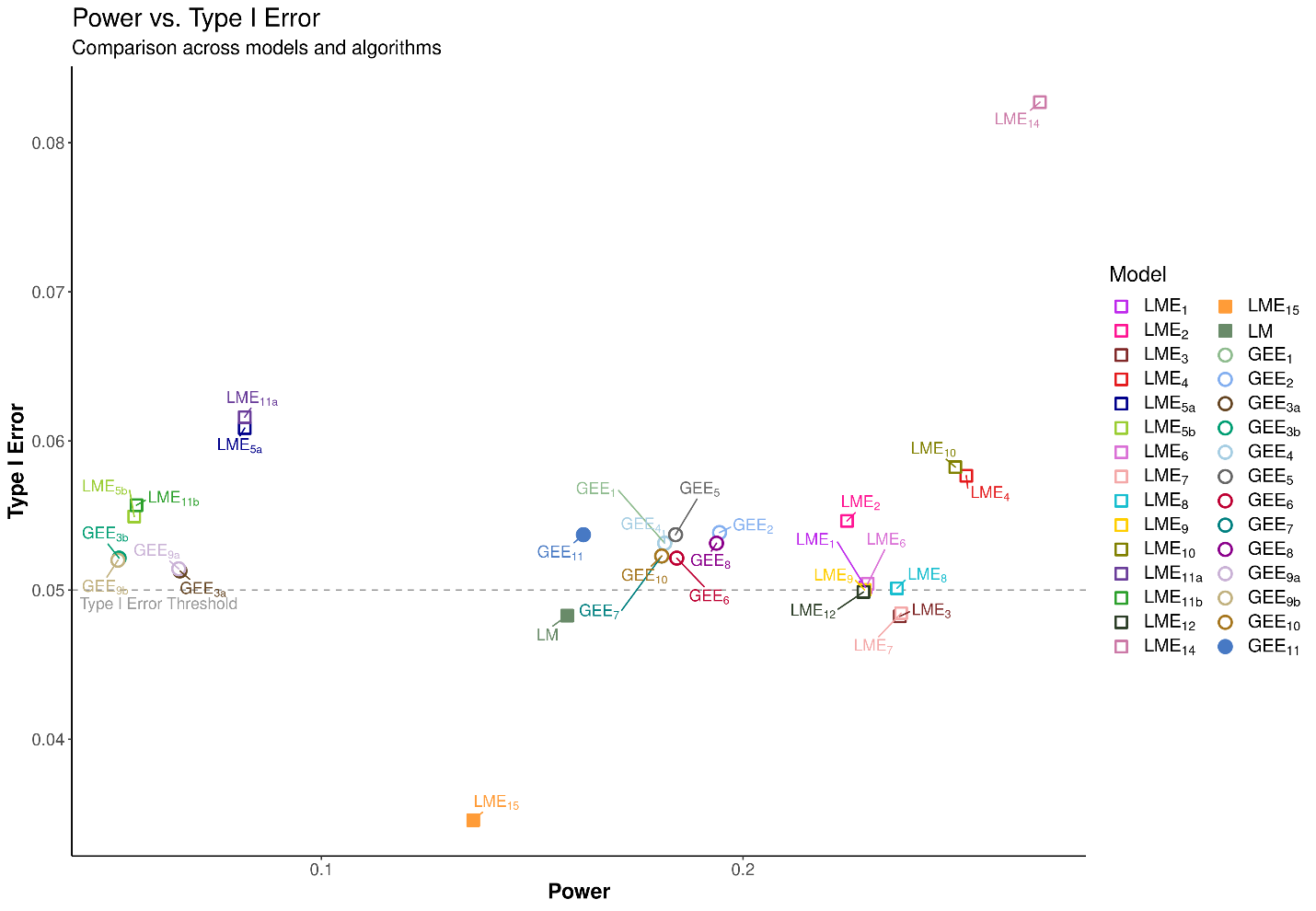

#### Figure S3.

Rejection rates of the SNP interaction test across simulation scenarios under the **nonlinear decline** scenario. Each point shows the percentage of simulations with P < 0.05 for the SNP interaction term (or main term for the slope models), for each LME and GEE model (y-axis), using naive (red circles) or robust (blue triangles) SEs. LMEs are on the top panels and GEE are on the bottom panels. Columns show four scenarios: The first is power when the SNP affects the slope; The second is calibrated power when the SNP affects the slope, using an empirical critical value from the corresponding null simulations (same model and SE type); The third is the false-positive rate when the SNP affects only the baseline; The fourth is the type I error rate when there is no SNP effect. The grey vertical line indicates 5%. Similar results were observed under linear decline. Abbreviations: SNP = single nucleotide polymorphism; SE = standard error; LME = linear mixed-effects; GEE = generalized estimating equations; M = model.

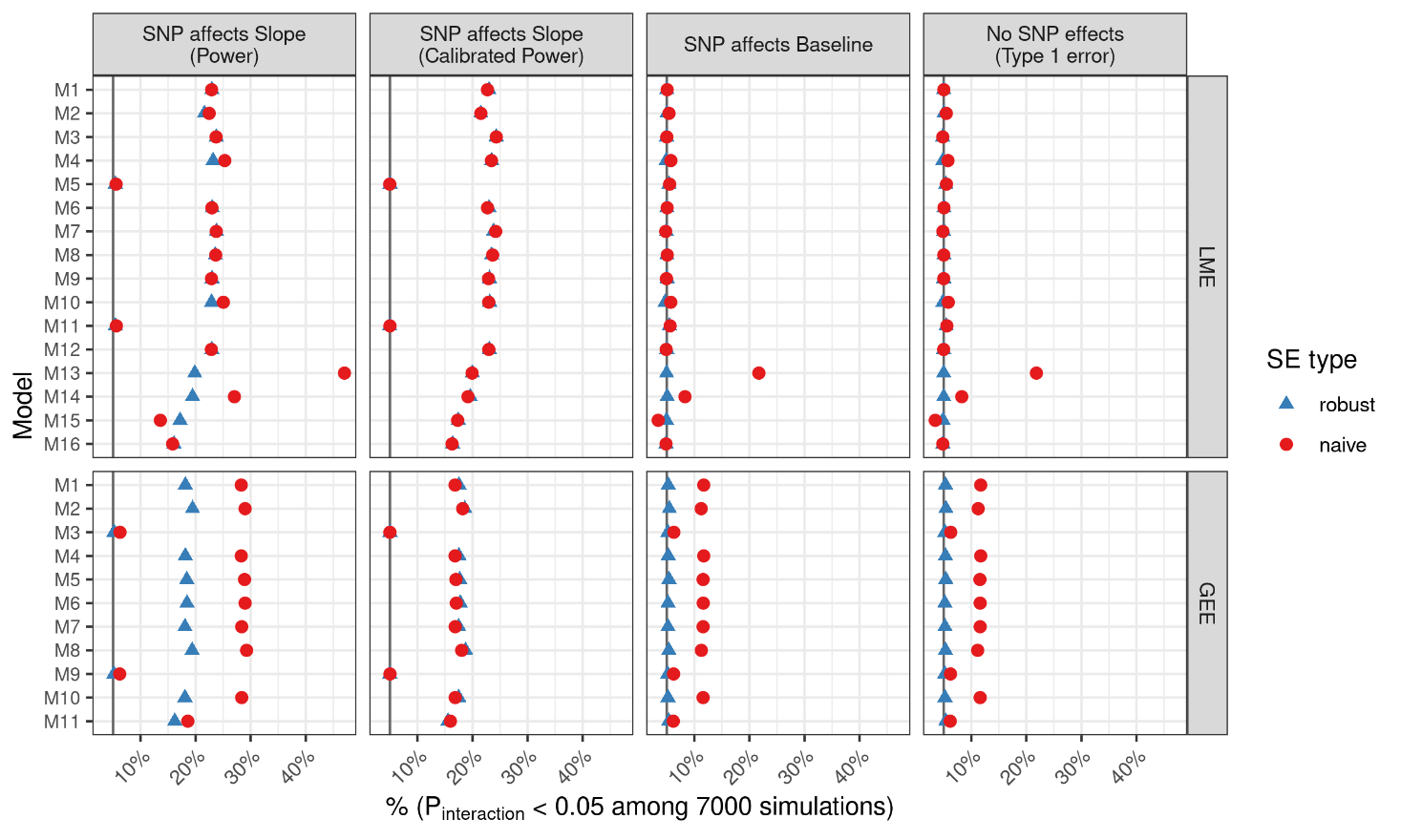

#### Figure S4.

Performance of GEE models using different working correlation structures. Each point shows the proportion of simulations with P < 0.05 for each GEE model (y-axis) using robust SEs. The working correlation structures are AR(1) (red triangles, used in our main analysis), exchangeable (green squares), independence (orange asterisks), and unstructured (blue crosses). Columns show power when the SNP affects the slope, the false-positive rate when SNP affects only the baseline, and the type I error rate when there is no SNP effect. The purple vertical line indicates 0.05. Abbreviations: GEE = generalized estimating equations; SNP = single nucleotide polymorphism; SE = standard error; AR(1) = first-order autoregressive.

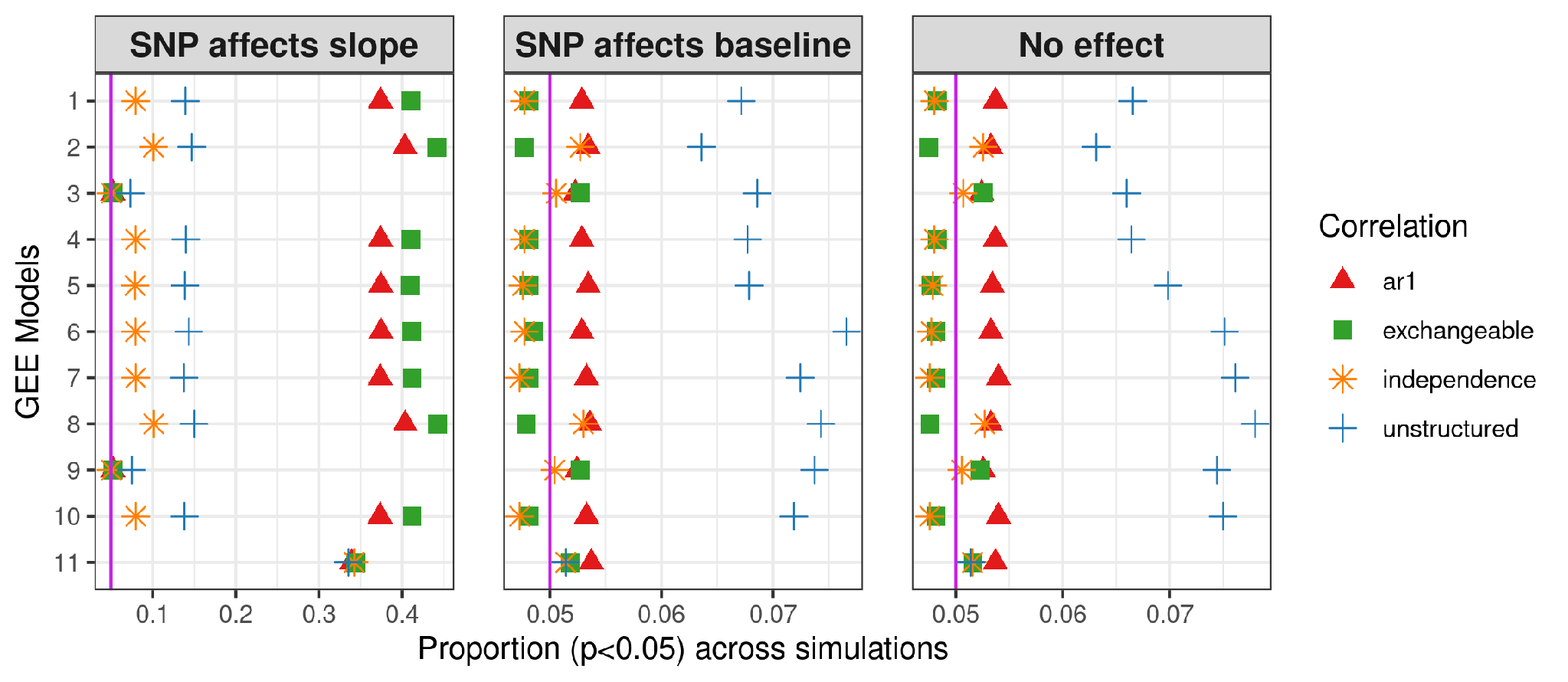

#### Figure S5.

Effects of consistent current smoking × time interactions on FEV_1_ in LME models. Random-effects meta-analysis estimates and 95% confidence intervals are shown for each model. Colors represent smoking × time interaction models (red) and slope models (LME models 15 and 16; grey). Two cohorts (Lovelace and COPDGene) were excluded from this analysis because they do not include never-smokers. The dashed vertical line indicates no effect. Abbreviations: LME = linear mixed-effects; FEV_1_ = forced expiratory volume in 1 second; Lovelace = Lovelace Smokers Cohort; COPD = chronic obstructive pulmonary disease.

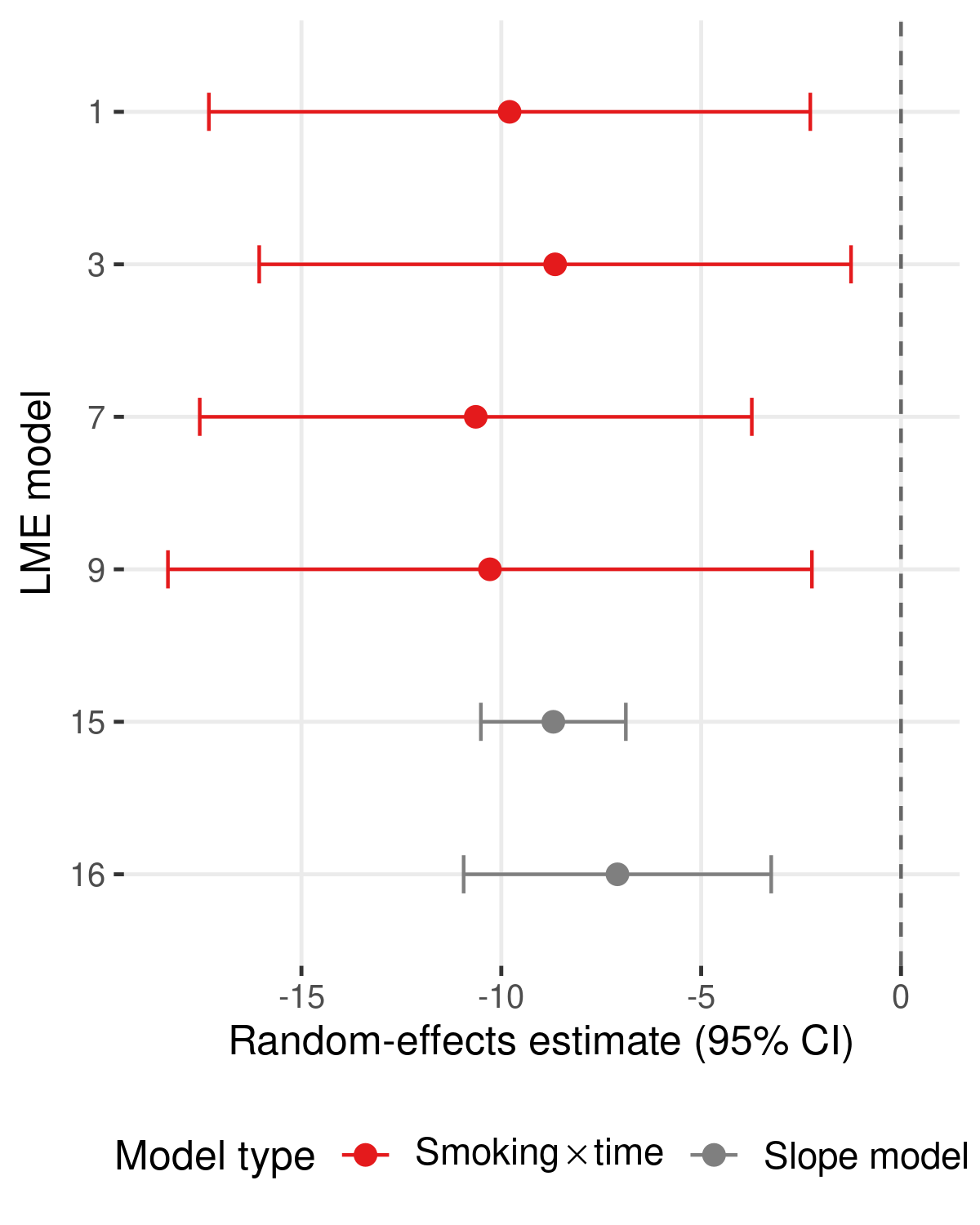

#### Figure S6.

Meta-analysis results of **null** SNPs with FEV_1_ decline in **LME** models. Random-effects meta-analysis estimates and 95% confidence intervals are shown for each model. Colors represent the model type: SNP × time (red), SNP × age (blue), and slope models (LME models 15 and 16; grey). * denotes effects with BH-adjusted p-values < 0.1, with adjustment performed within each model across the 12 SNPs tested. The dashed vertical line indicates no effect. Abbreviations: LME = linear mixed-effects; SNP = single nucleotide polymorphism; FEV_1_ = forced expiratory volume in 1 second; MAF = minor allele frequency; BH = Benjamini-Hochberg.

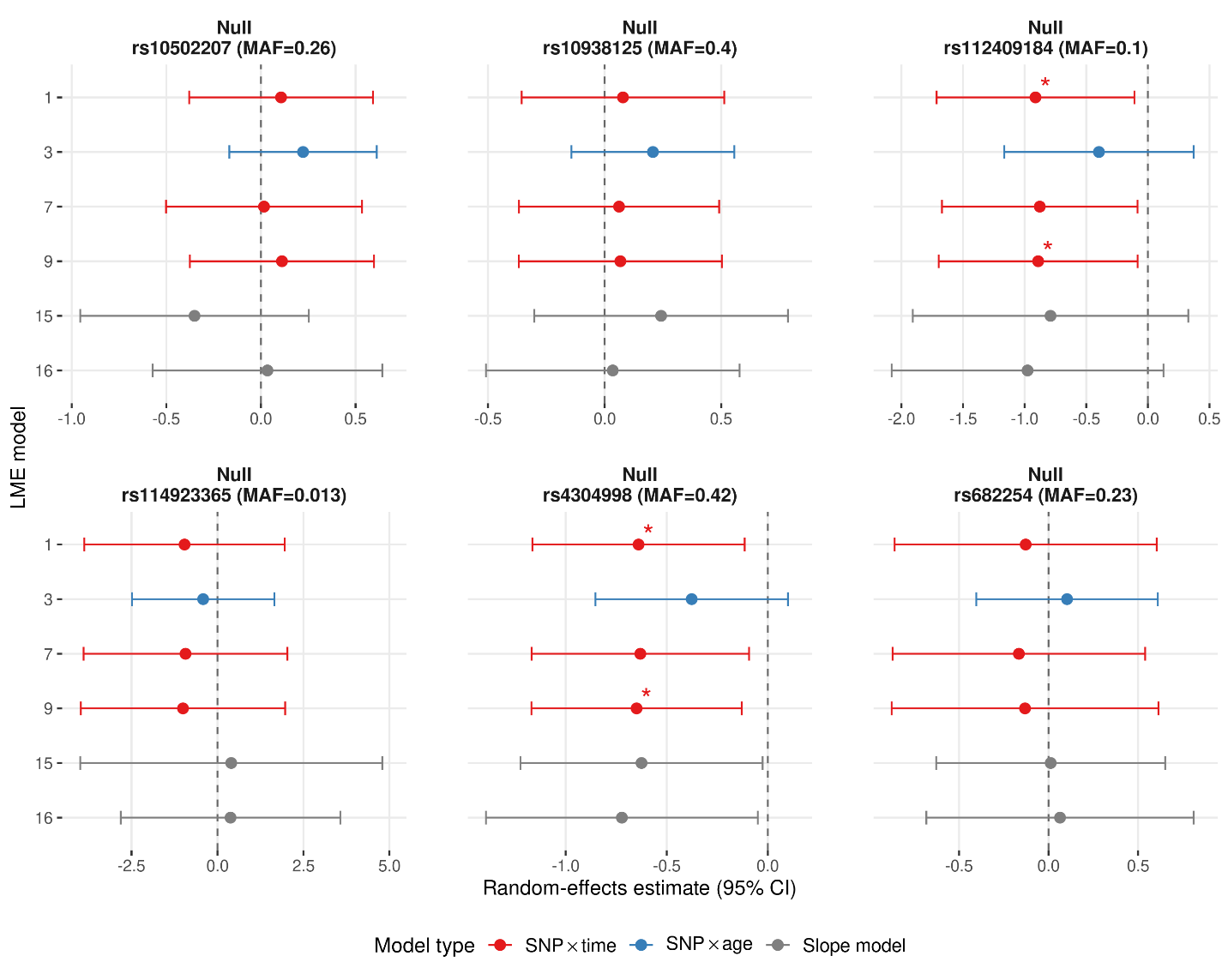

#### Figure S7.

Meta-analysis results of SNPs with FEV_1_ decline in **GEE** models. Random-effects meta-analysis estimates and 95% confidence intervals are shown for each model. Colors represent the model type: SNP × time (orange), SNP × age (green), and the slope model (GEE model 11; grey). * denotes effects with BH-adjusted p-values < 0.1, with adjustment performed within each model across the 12 SNPs tested. MAFs shown here are from the cohorts in the LME analysis for consistency. The dashed vertical line indicates no effect. The corresponding null SNP associations are shown in **Figure S8**. Abbreviations: GEE = generalized estimating equations; SNP = single nucleotide polymorphism; FEV_1_ = forced expiratory volume in 1 second; MAF = minor allele frequency; BH = Benjamini-Hochberg.

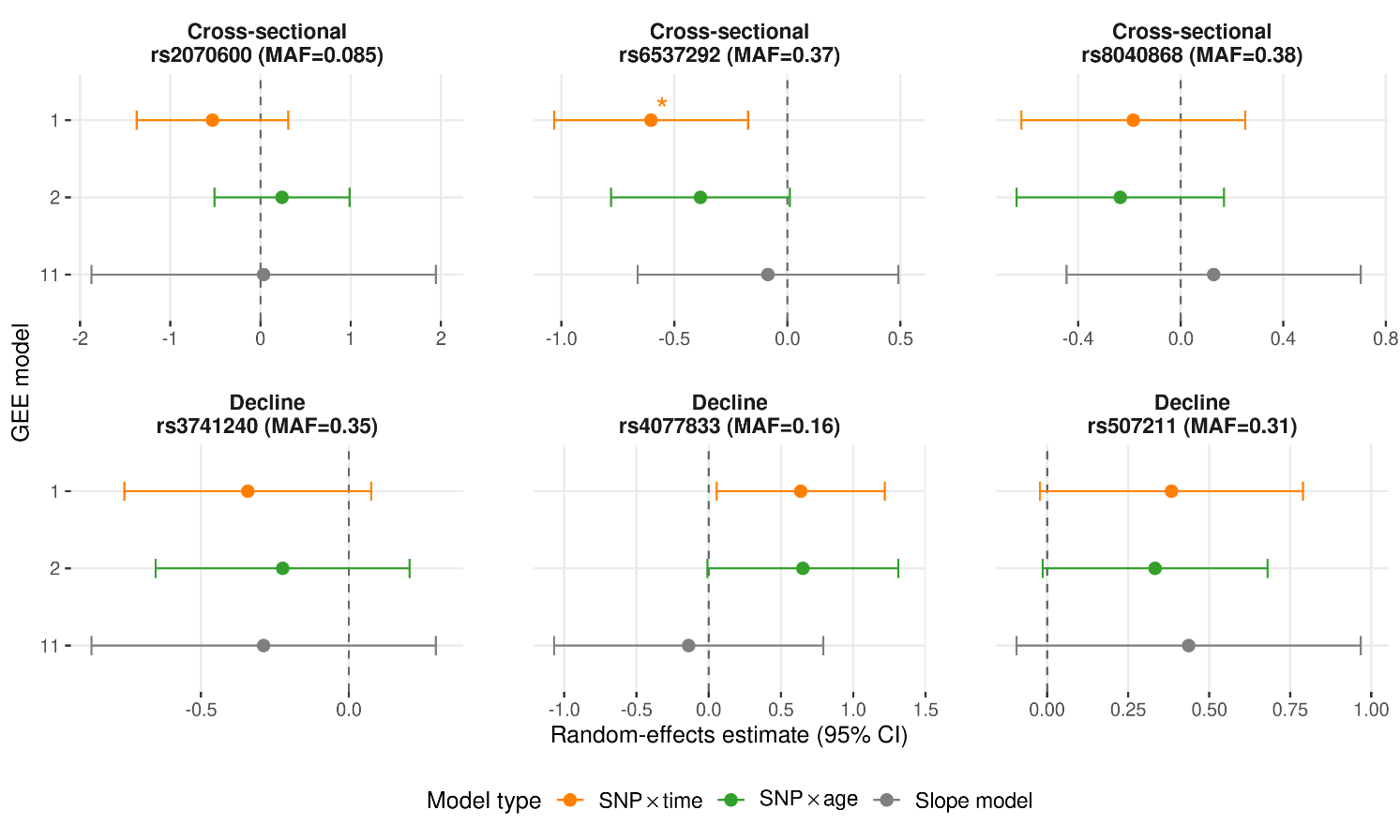

#### Figure S8.

Meta-analysis results of **null** SNPs with FEV_1_ decline in **GEE** models. Random-effects meta-analysis estimates and 95% confidence intervals are shown for each model. Colors represent the model type: SNP × time (orange), SNP × age (green), and the slope model (GEE model 11; grey). * denotes effects with BH-adjusted p-values < 0.1, with adjustment performed within each model across the 12 SNPs tested. MAFs shown here are from the cohorts in the LME analysis for consistency. The dashed vertical line indicates no effect. Abbreviations: GEE = generalized estimating equations; SNP = single nucleotide polymorphism; FEV_1_ = forced expiratory volume in 1 second; MAF = minor allele frequency; BH = Benjamini-Hochberg.

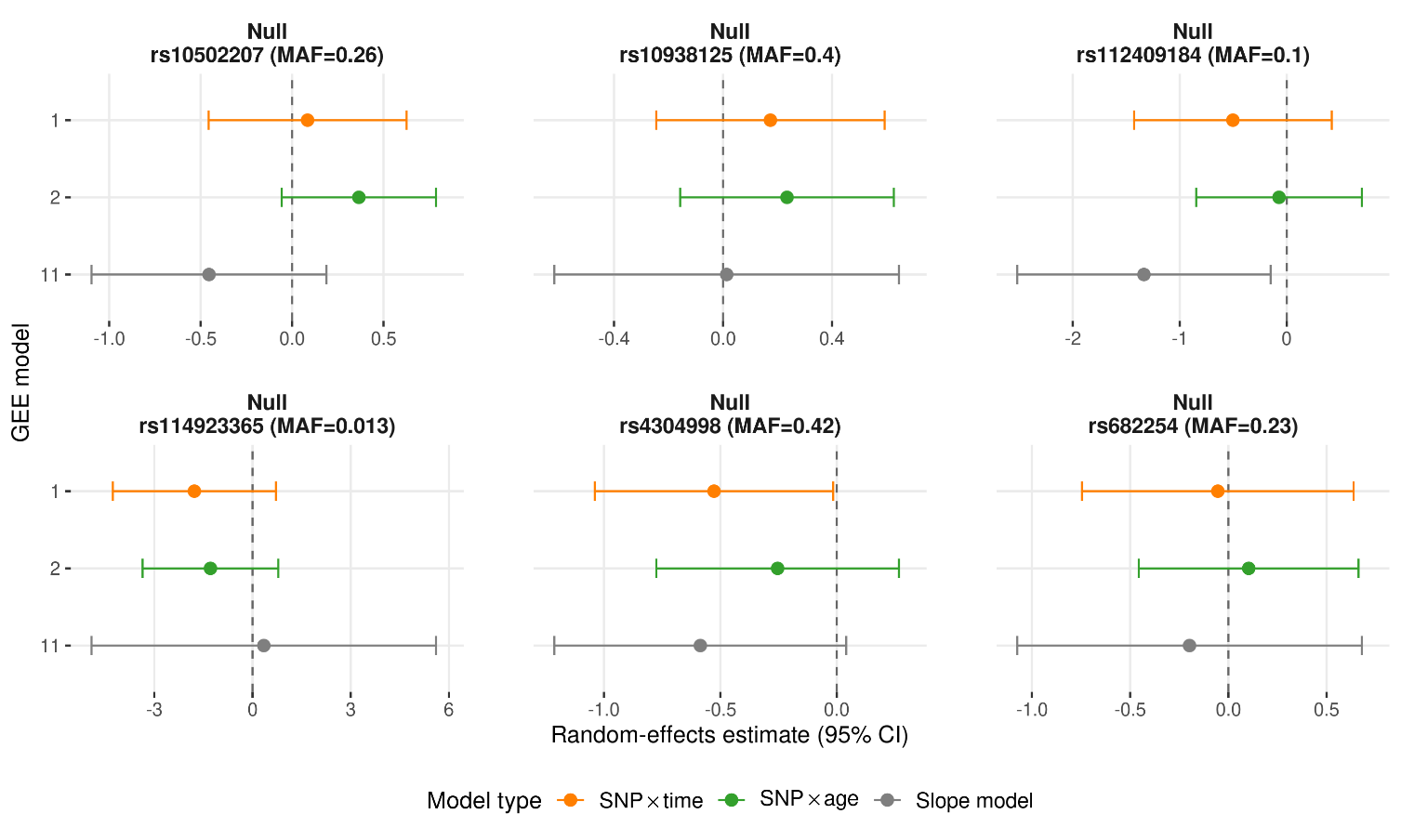

#### Figure S9.

Meta-analysis results for SNP associations with FEV_1_ decline in LME models, including all cohorts and **excluding the discovery cohorts** from Tang et al. (CARDIA European ancestry, CHS European ancestry, and FHS). Random-effects meta-analysis estimates and 95% confidence intervals are shown for each model, with circles for all cohorts (from **Figure 6**) and triangles for the analysis excluding the discovery cohorts. Colors represent the model type: SNP × time (red), SNP × age (blue), and slope models (grey). * denotes effects with BH-adjusted p-values < 0.1, with adjustment performed within each model across the 12 SNPs tested. Abbreviations: LME = linear mixed-effects; SNP = single nucleotide polymorphism; FEV_1_ = forced expiratory volume in 1 second; MAF = minor allele frequency; MAF_full = MAF across all cohorts; MAF_sub = MAF for the subset cohorts; BH = Benjamini-Hochberg; CARDIA = the Coronary Artery Risk Development in Young Adults study; CHS = the Cardiovascular Health Study; FHS = the Framingham Heart Study.

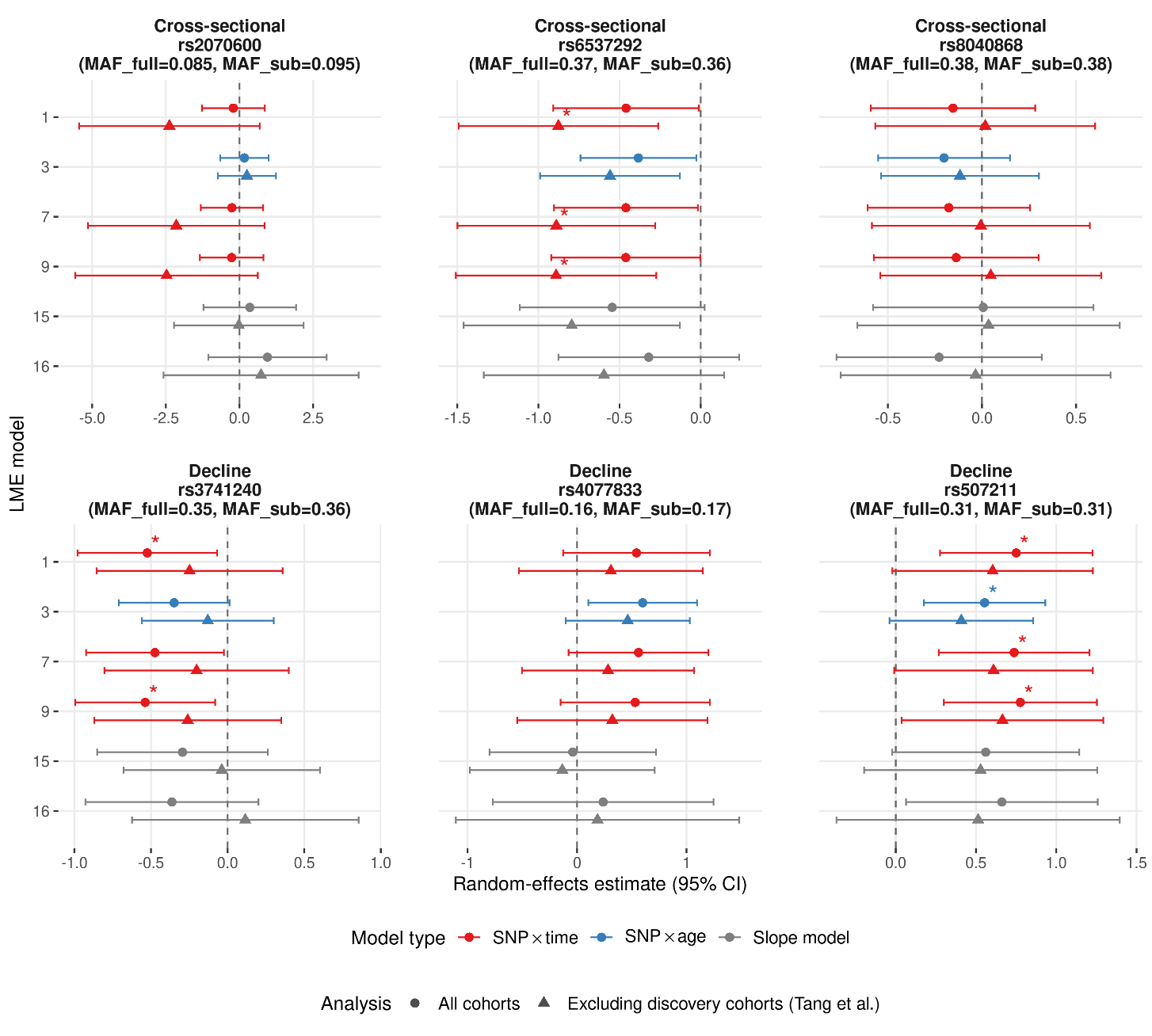
